# Evidence-Aware Grace Periods for Smartwatch-Based Out-of-Hospital Cardiac Arrest Detection

**DOI:** 10.64898/2026.12.18.26370874

**Authors:** Roelof G. Hup, Chaimae Bouchnaf, Hanno L. Tan, Reinder Haakma, Xi Long, Rik Vullings

**Author notes:** Corresponding author (X. Long).

## Abstract

Smartwatch-based detection of out-of-hospital cardiac arrest (OHCA) could start the chain of survival, but false alarms to emergency medical services (EMS) remain a barrier. Current systems add a grace period after sensor-data classification, during which the wearer can cancel the alarm before the EMS is alerted. This grace period has a fixed duration, regardless of the sensor evidence. We propose an evidence-aware grace period (EAGP) that sequentially fuses two information sources, photoplethysmography- and accelerometry-based detection evidence and the wearer’s non-response to a local alarm, in a Bayesian state-space filter. The EMS is alerted once the fused evidence suffices. We compared EAGP with a fixed-duration grace period (FDGP) on wrist-worn data from 60 participants (784 simulated OHCA episodes, 7,507 hours of event-free recording) and alarm response times from 25 participants in a second study. Both policies were optimized with a multi-objective evolutionary algorithm for local and EMS alarm sensitivity, false alarm rates, and arrest-to-alert time, and evaluated with repeated cross-validation. At an EMS alarm sensitivity of at least 60%, EAGP produced 43–81% fewer false EMS alarms than FDGP (geometric mean ratio 0.19–0.57; simultaneous 95% confidence limits 0.08–0.997) at arrest-to-alert times of 8.5–47 s, without significantly lower sensitivity at any tested false alarm rate. EAGP also achieved a higher hypervolume across all objectives. Without wearer response, EAGP delayed EMS alerts by 34 s more in false than in true arrest alarms. Fusing wearer non-response with sensor evidence reduces false EMS alarms, complementing better detection models; prospective validation with real alarms is needed.

## 1. Introduction

Out-of-hospital cardiac arrest (OHCA) is one of the leading causes of mortality worldwide [1]. The latest European registry of cardiac arrest study reports an annual incidence of 82.3 OHCA cases per 100,000 population and an average survival rate of 7.5% across Europe in cases where emergency medical services (EMS) started or continued cardiopulmonary resuscitation [2]. Each additional minute between the emergency call and the first defibrillation attempt is estimated to decrease survival rate to hospital discharge by 6% [3]. Therefore, early initiation of the chain of survival is essential. However, 20.0% to 46.8% of OHCA cases treated by EMS in European registries are unwitnessed, leading to delayed initiation of the chain of survival, delayed treatment, and low survival rates [1].

Several research groups have recently explored smartwatch-based (witness-independent) OHCA detection to initiate the chain of survival. Work by the BECA consortium [4– 6], DETECT consortium [7, 8], HEART-SAFE consortium [9, 10], and Google Research [11] shows promising detection performance and feasibility of wide-scale implementation. However, too many false alarms remain a major barrier to acceptance by a wider population of end-users, as they cause unnecessary EMS dispatches and may undermine trust in the technology [10, 12]. Reducing false alarms without delaying true alerts is a general problem in time-critical alarm systems, in which an alarm is often confirmed or canceled by a human before it escalates [13, 14].

Despite differing approaches, these systems share two largely independent stages: sensor-based detection using, for example, photoplethysmography (PPG) and accelerometry, and a grace period of pre-set duration, during which a local alarm prompts the wearer to cancel a false alarm. Such a grace period is used or proposed in several systems [7, 10, 11]. Whenever sensor-based detection identifies OHCA and the wearer does not respond within the grace period, the EMS are automatically notified.

The grace period acts as a fail-safe. Longer grace periods generally result in fewer false EMS alarms, potentially reducing the false EMS alarm rate by more than 99% [15], but delay the EMS alert in true arrests. However, the strict independence of the two stages makes suboptimal use of the available information, as evidence relevant to notifying the EMS is not shared across stages, and the sensor evidence and the wearer’s response are never fused. First, the pre-set grace period is independent of the strength of the sensor evidence, that is, how strongly the pulse and motion signals from the watch indicate OHCA. As a result, the duration of the grace period may be poorly matched to the available evidence, while it directly affects the false EMS alarm rate and the arrest-to-alert time — the time from collapse to EMS notification. For example, when sensor measurements provide strong evidence for OHCA, a long grace period offers little additional protection against false EMS alarms while increasing the arrest-to-alert time. In contrast, sensor measurements providing weak evidence for OHCA do warrant a longer grace period as a fail-safe.

Second, once the grace period has started, subsequent sensor measurements are used at most in fixed, rule-based checks, such as cancellation upon wearer motion [11] or upon the return of pulsations [16], rather than being weighed against the evidence that triggered the alarm, potentially increasing false or missed EMS alarms. For example, ambiguous motion during the grace period should cancel an alarm triggered by weak evidence, but not one triggered by strong evidence; a fixed rule cannot make this distinction.

In this work, we propose the evidence-aware grace period (EAGP), a Bayesian alarm policy that abandons the independence between the detection and grace period stages. It sequentially fuses two information sources, the sensor evidence and the wearer’s non-response to the local alarm, in a single Bayes filter, and alerts the EMS once the fused evidence for OHCA is strong enough. Non-response is informative because a conscious wearer usually cancels a false local alarm within a few seconds [15], so every further second without a response adds evidence for OHCA. To our knowledge, no previous alarm policy uses continued non-response as likelihood evidence that grows with the time since the alarm. As both stages have several thresholds that together set sensitivity, false alarm rates, and arrest-to-alert time, we optimize them jointly with a multi-objective evolutionary algorithm, and show that adapting the grace period to this evidence reduces false EMS alarms by up to 81% at equal arrest-to-alert time compared with a fixed-duration grace period.

The contributions of this work are:

- EAGP, an alarm policy that fuses sensor evidence and the wearer’s non-response to a local alarm in a single Bayes filter, with two-stage escalation to a local alarm and an EMS alarm;
- the derivation of incremental log-likelihood ratios from the output of a recurrent detection model, so that it can provide the sensor evidence for the Bayes filter;
- joint multi-objective optimization of the detection and alerting stages for five objectives, covering sensitivity and false alarm rates of both alarm stages and the arrest-to-alert time;
- a comparison with a fixed-duration grace period using repeated participant-level cross-validation, including clinical performance, summary indicators, and sensitivity and robustness analyses;
- a mechanism analysis showing that EAGP waits longer before escalating false alarms than true arrest alarms.

Section 2 reviews related work, Section 3 describes the methods, and Sections 4 and 5 present and discuss the results. Table 1 lists the abbreviations used throughout.

**Table 1.**
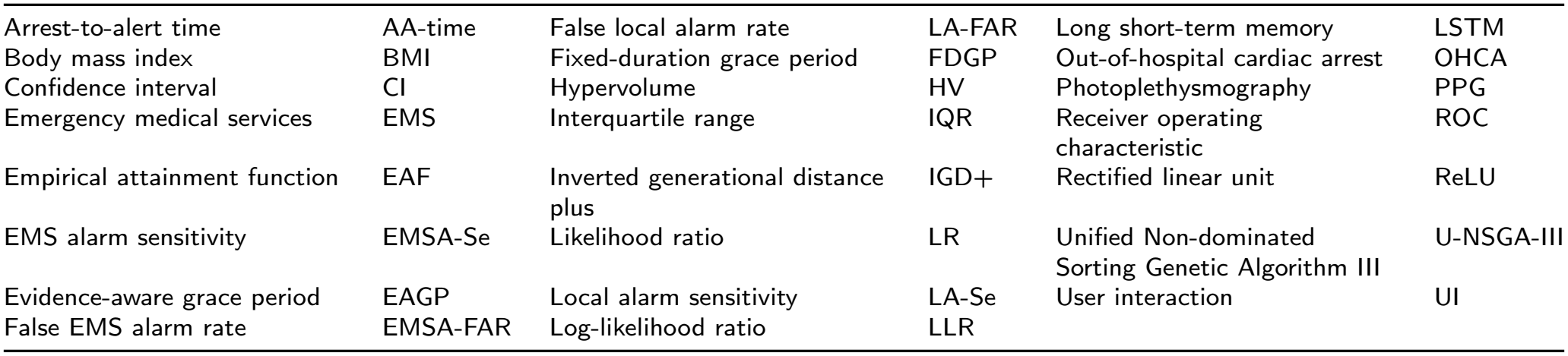
List of abbreviations.

|  |  |  |  |  |  |
|---|---|---|---|---|---|
| Arrest-to-alert time | AA-time | False local alarm rate | LA-FAR | Long short-term memory | LSTM |
| Body mass index | BMI | Fixed-duration grace period | FDGP | Out-of-hospital cardiac arrest | OHCA |
| Confidence interval | CI | Hypervolume | HV | Photoplethysmography | PPG |
| Emergency medical services | EMS | Interquartile range | IQR | Receiver operating characteristic | ROC |
| Empirical attainment function | EAF | Inverted generational distance plus | IGD+ | Rectified linear unit | ReLU |
| EMS alarm sensitivity | EMSA-Se | Likelihood ratio | LR | Unified Non-dominated Sorting Genetic Algorithm III | U-NSGA-III |
| Evidence-aware grace period | EAGP | Local alarm sensitivity | LA-Se | User interaction | UI |
| False EMS alarm rate | EMSA-FAR | Log-likelihood ratio | LLR |  |  |

## 2. Related work

### 2.1. Alerting in wearable OHCA detection

A recent systematic review identified 13 studies on wearable-based automated cardiac arrest detection and alerting, most of which used PPG from a wristband [17]. Where the alerting stage is described, the studies place it after the detection stage as a separate, fixed-duration check. One of the identified studies was performed by Google [11]. This system starts a 15-s haptic stage, during which purposeful motion clears the alert, followed by a 20-s countdown that only a tap on the device can cancel before an automatic emergency call. HEART-SAFE’s proof-of-principle app plans a 20-s cancellation window [10], and DETECT terminates an alarm when PPG pulsations return [16] and plans to use accelerometry to rule out arrest during continued movement [7, 12]. In our earlier work, we quantified how the duration of such a grace period reduces the false EMS alarm rate [15]. In all of these systems, the duration of the grace period and the rules applied during it are independent of the strength of the sensor evidence. We refer to this design as a fixed-duration grace period (FDGP) and use it as the baseline in this work.

### 2.2. Delays and false alarms in other alarm systems

Beyond OHCA detection, it is well known that waiting before raising an alarm trades false alarms for delay. In the intensive care unit, a delay of 14 or 19 s before presenting an alarm would remove 50% or 67% of ignored and ineffective alarms [13]. Closest to an evidence-dependent grace period, Schmid et al. developed an adaptive time delay that delays each alarm depending on the grade of threshold deviation [18]. In industrial alarm design, delay-timers and deadbands (hysteresis) are evaluated by the trade-off between false alarm rate, missed alarm rate, and averaged alarm delay [19], the same three-way trade-off as between sensitivity, false alarm rate, and arrest-to-alert time in this work. False alarms have also been suppressed by fusing several physiological signals and their signal quality [20]. In all of these approaches, however, the delay is a deterministic rule on the signal, and the operator’s or patient’s behavior is not used as evidence.

### 2.3. Fusing sensor evidence with human input

In information fusion, humans are increasingly treated as soft sensors, whose reports are fused with data from physical sensors and whose reliability has to be characterized like that of a physical sensor [21]. In decision fusion, the decisions of several sources are combined by weighting their log-likelihood ratios by the reliability of each source [22], and a human’s label can be combined with a classifier’s calibrated probabilities through the human’s confusion matrix [23]. Sequential decision fusion extends this to observations that arrive over time, with a binary decision at a stopping time [24]. In these approaches, the human contributes an explicit report.

The absence of an expected observation can also be evidence. In target tracking, expected but missing detections, termed negative sensor evidence, are included in the Bayesian update through a detailed sensor model [25]. In distributed computing, accrual failure detectors express the suspicion that a process has crashed as a continuous level that grows with the time since its last heartbeat; this level follows from the distribution of heartbeat inter-arrival times [26]. EAGP applies this principle to the wearer of an OHCA detection system. The distribution of response times to a local alarm acts as the sensor model, and the probability of not yet having responded gives the likelihood of continued non-response.

Wearable and home alarm systems do combine sensor detections with the human’s response, but by fixed rules. A detection starts a cancelable alarm, and the response, or its absence within a fixed window, decides the outcome, as in the grace periods described above. Beyond that, users’ feedback on alarms is used offline, for example to personalize and retrain a fall detector [14]. The closest work we found is a robot emergency support system that shortens a no-response deadline of 60, 40, or 20 s according to heuristic severity levels, whose score is explicitly not a calibrated probability [27].

### 2.4. Sequential Bayesian decision-making

The Bayes filter recursively predicts the state of a hidden Markov process and updates it with the likelihood of new observations [28, 29]. Quickest change detection addresses the trade-off between detection delay and false alarms for an abrupt change, for example by accumulating log-likelihood ratios with the CUSUM procedure [30], or, in the Bayesian formulation of Shiryaev, by thresholding the posterior probability of a change under a Markov prior [31, 32]. EAGP builds on this framework but differs in three respects. First, it escalates in two stages, a local alarm and then an EMS alarm, and can de-escalate with hysteresis. Second, its observation model changes once the local alarm starts, as non-response evidence enters. Third, its thresholds are tuned by multi-objective optimization rather than derived analytically for a single trade-off.

### 2.5. Multi-objective optimization of operating points

When a system has a single decision threshold, its trade-offs can be obtained by sweeping that threshold, as for a receiver operating characteristic (ROC) curve. With several decision variables, sweeping becomes infeasible, and multi-objective evolutionary algorithms can search for the Pareto front instead. Kupinski and Anastasio, for example, optimized all parameters of a classifier for sensitivity and specificity simultaneously, so that the Pareto front itself formed an ROC curve [33]. Reference-direction-based algorithms such as Unified Non-dominated Sorting Genetic Algorithm III (U-NSGA-III) extend this search to many objectives [34]. FDGP and EAGP each have several decision variables, spread over the detection and alerting stages, and are evaluated on five objectives, so their trade-offs cannot be obtained by sweeping a single threshold.

## 3. Methods

The proposed system fuses two information sources in a single Bayes filter (Section 3.2). The first is sensor evidence, estimated by a neural network from PPG and accelerometry as incremental likelihood ratios (Section 3.3) and extended synthetically beyond the short simulated arrests (Section 3.3.4). The second is the wearer’s response or continued non-response to a local alarm. An alarm policy acts on the resulting posterior odds of OHCA and decides when to raise or cancel local and EMS alarms; we compared the proposed EAGP policy, which uses the non-response evidence, with an FDGP baseline (Section 3.4). The decision variables of both policies were optimized for five objectives on validation participants and evaluated on held-out test participants in 100 cross-validation splits (Sections 3.5 and 3.6). The resulting test Pareto fronts were compared in terms of clinical performance, summary indicators, robustness to modeling assumptions, and the mechanism behind the difference (Sections 3.7–3.11).

### 3.1. Data acquisition

To test the performance of the two policies, we used two datasets: one containing sensor data of simulated cardiac arrests and event-free data (BECA-S1), used to train and calibrate the detection model and to simulate OHCA episodes, and one providing information on how wearers respond to smartwatch alarms (BECA-S7), used to simulate the wearers’ responses and EAGP’s non-response evidence.

The prospective observational BECA-S1 study investigated the ability of a wrist-worn device to detect loss of pulse and motionlessness during daily life based on PPG and accelerometry [6]. Participants wore a watch for one week and were instructed to perform 25 simulated arrests by inflating an upper-arm cuff to 200–220 mmHg for 20 s, stopping the pulsatile flow at the wrist, and logging the start and end of each occlusion. Participants with fewer than 20 annotated occlusions were excluded in this work.

The behavioral BECA-S7 study measured wearer response times to local smartwatch alarms [15]. Participants wore a programmable smartwatch and canceled auditory, tactile, and audiotactile alarms, produced at random times, by tapping the screen as quickly as possible. In this work, we used the survival curve of the tactile and audiotactile alarms published in that study, including its 95% confidence limits. Both studies were approved by their institutional ethics boards (BECA-S1: Medical Ethics Review Committee of Amsterdam UMC, 2023.1033 - NL85389.018; BECA-S7:

Ethical Review Board of the Human Technology Interaction group at Eindhoven University of Technology, ref. 1906) and conducted in accordance with the Declaration of Helsinki. All participants provided written informed consent. The present work is a secondary analysis.

### 3.2. Bayesian state-space model

A Bayes filter was used to keep a running estimate of the odds that the wearer was in cardiac arrest. We modeled the cardiac status of the wearer as a two-state discrete-time Markov process [28], with states *H*_*k*_ = 0 (non-OHCA) and *H*_*k*_ = 1 (OHCA) at time step *k* and a step size of Δ*t* = 1 s. The transition probability matrix, indicating the one-step transition probabilities from one state to another, is then defined as

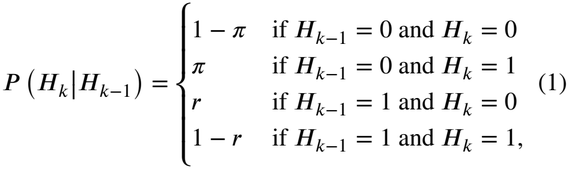

where *π* is the one-step transition probability of someone going into cardiac arrest, and *r* the one-step transition probability of leaving the OHCA state, e.g., by return of spontaneous circulation. Assuming an OHCA incidence of 82.3 cases per 100,000 person-years (*λ* = 8.23 · 10^−4^ per person-year) [2], a year having *T* = 60 · 60 · 24 · 365 = 31,536,000 seconds, and an OHCA episode lasting *D* = 600 seconds, we modeled *π* using a Poisson continuous-time hazard model, i.e.,

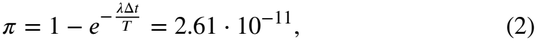

and we modeled *r* by

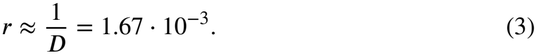

Propagating the posterior odds

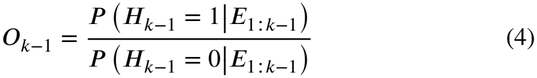

of the cumulative evidence *E*_1:*k*−1_ through Equation (1), the prior odds within this Bayes filter are

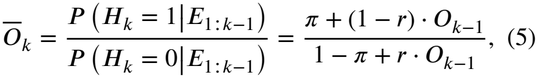

with the associated posterior odds

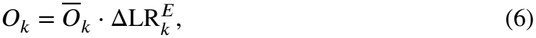

where 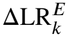 is the incremental likelihood ratio (LR) based on the evidence provided at step *k* by the alarm policy (Sections 3.4.1 and 3.4.2), including the sensor evidence (Section 3.3). This update assumes that the evidence at step *k* is conditionally independent of the earlier evidence *E*_1:*k*−1_ given *H*_*k*_.

In the absence of new evidence 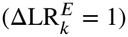, the posterior odds converge to the stationary odds *O*^∗^, the fixed point of Equation (5). Substituting *O*_*k*_ = *O*_*k*−1_ = *O*^∗^ gives (*O*^∗^ + 1) (*r* · *O*^∗^ − *π*) = 0, and as *O*^∗^ *>* 0,

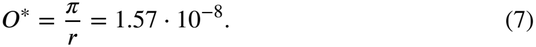

The initial prior *Ō* _1_ = *P (H*_1_ = 1) /*P (H*_1_ = 0) was set to *O*^∗^, so that the filter starts at its stationary odds and, without evidence, remains there. *O*^∗^ is therefore used as the reference for the threshold bounds of both alarm policies.

### 3.3. Sensor-derived evidence estimation

The sensor evidence 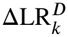 was obtained from a detection model trained on the BECA-S1 sensor data. The PPG and accelerometry were prepared and converted into features (Section 3.3.1), from which a neural network classified each step as OHCA or non-OHCA (Section 3.3.2). The network output was converted into cumulative and then incremental log-likelihood ratios (Section 3.3.3), which were extended beyond the end of the short simulated arrests (Section 3.3.4).

#### 3.3.1. Data preparation and feature extraction

The BECA-S1 participants were divided into training participants (detector training), validation participants (calibration, early stopping, and policy optimization), and test participants (evaluation on unseen participants). The occlusions had been annotated in the BECA-S1 study: two researchers independently marked the loss of pulse in the PPG within 10-minute windows around the occlusion times logged by the participants, and resolved differences by consensus [6]. For this work, each recording was cut into records: uninterrupted stretches of included signal from one recording file. A record ended at each included occlusion, so that every record started with event-free signal and either ended in an occlusion or contained none. Event-free stretches of 60 s or less were discarded. Following the BECA-S1 study, an occlusion was included if it lasted at least 10 s, as shorter occlusions leave too little time to detect the loss of pulse, and if it was preceded by at least 60 s of event-free signal, which gives the detection model a run-up period. Two kinds of periods were excluded from the records: the 15 minutes after each annotated occlusion, to allow for cardiopulmonary recovery and for the participant’s behavior to return to daily-life conditions, and the 15 minutes before and after each logged occlusion that the annotators could not confirm, to exclude periods of ambiguity. Occlusions overlapping an excluded period were not included.

The PPG and three-axis accelerometry were both acquired at 32 Hz. The PPG was band-pass filtered (0.5–10 Hz) to remove baseline wander and high-frequency noise, and gravity was removed from the accelerometry by high-pass filtering (0.2 Hz), both with fourth-order Butterworth filters; all filters and rolling windows were causal to allow for online processing. Four features were computed over a trailing 2-second window, each chosen to change when the pulse is lost or the wearer stops moving. From the PPG, these were pulsatility (rolling standard deviation), which drops without a pulse, and periodicity (zero-crossing rate) and waveform sharpness (Hjorth Mobility [35]), two amplitude-invariant measures that rise when the PPG turns into broadband noise. From the accelerometry, motion was computed as the rolling standard deviation of the acceleration magnitude. The PPG and its rolling standard deviation were compressed with an inverse hyperbolic sine to preserve small pulses, and all channels were scaled with parameters inferred from the training participants only. This resulted in eight channels: the filtered PPG, the three acceleration axes, pulsatility, periodicity, waveform sharpness, and motion. These channels were segmented into 1-second segments of 32 samples (Figure 1).

**Figure 1.**
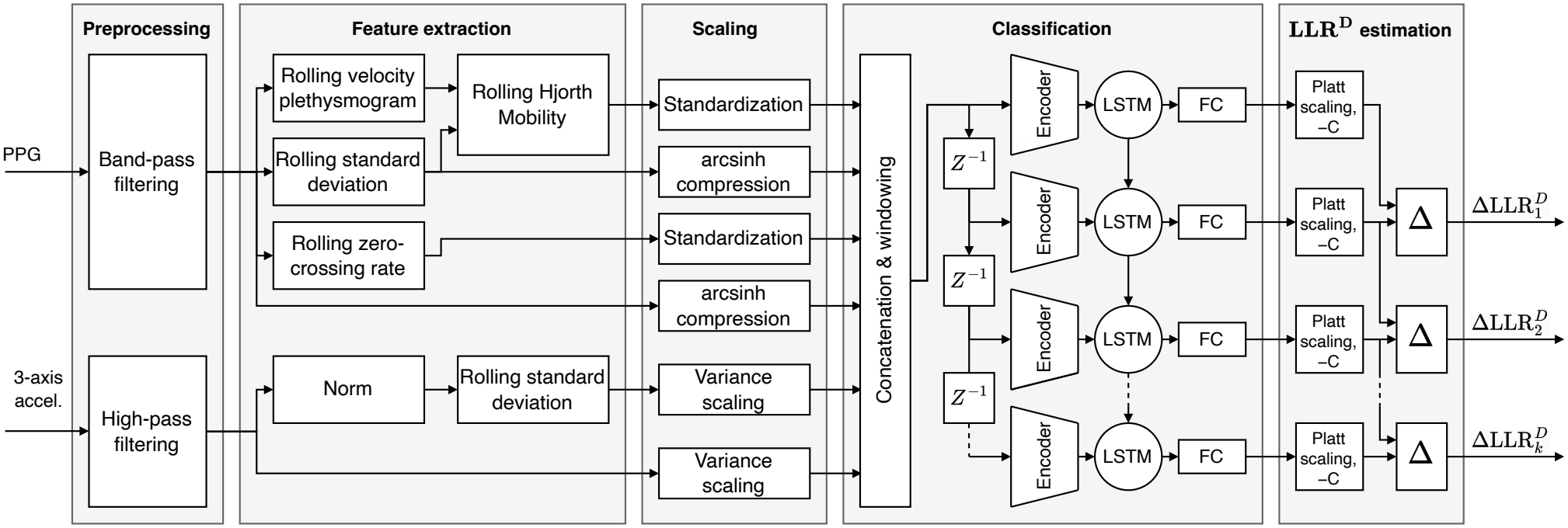
Pipeline of the detection model, consisting of preprocessing of the photoplethysmography (PPG) and accelerometry (accel.) signals, feature extraction, scaling, classification with a long short-term memory (LSTM) and a fully connected (FC) layer, and log-likelihood ratio (LLR) estimation. *Z*^−1^ denotes a delay of one step (one 1-second segment), and Δ the exact increment of Equation (10), computed from 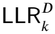 and 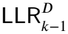. *C* is the log prior odds of cardiac arrest in the class-balanced batches used for training and calibration.

The feature set was deliberately reduced compared with our earlier detection model [5] to obtain a higher false alarm rate. This allowed false alarm rates to be estimated precisely from the fixed-size dataset with fewer stochastic replications. Both policies received the same sensor evidence, and the implications for the size of the benefit are discussed in Section 5.6.

#### 3.3.2. Neural network classifier

The 1-second segments were the input to a recurrent neural network classifier, trained on the training participants with early stopping on the validation participants. A shared encoder applied two convolutional blocks (convolution → rectified linear unit → batch normalization → dropout → max pooling) to each segment, followed by convolution, ReLU, batch normalization, and global average pooling. Each encoded segment was the input of a long short-term memory (LSTM) network, whose output was processed by a fully connected layer (Table 2). The model was trained on batches of 64 windows of 10–100 s, drawn from the training participants and only from records long enough for the window. Half of the windows ended inside an occlusion and half ended anywhere before one. The Adam optimizer was used with a learning rate of 10^−3^ and a class-balanced binary focal loss with *γ* = 3 [36], and training continued until convergence on validation loss. At inference, the network processed each record from its start, so that its output at step *k*, a single logit *z*_*k*_, depended on all sensor data up to step *k*, as required for the cumulative log-likelihood ratio 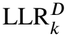 (Section 3.3.3).

**Table 2.** Classification neural network architecture, for *N*_seg_ signal segments, with rectified linear unit (ReLU) activations and a long short-term memory (LSTM) layer. All convolutions use a kernel size of 3 and padding of 1; max pooling uses a kernel size of 2.

| **Layer** | **Parameters** | **Output shape** |
|---|---|---|
| Input |  | *N*<sub>seg</sub> × 32 × 8 |
| Convolution | 16 filters | *N*<sub>seg</sub> × 32 × 16 |
| ReLU |  | *N*<sub>seg</sub> × 32 × 16 |
| Batch normalization |  | *N*<sub>seg</sub> × 32 × 16 |
| Dropout | Rate 0.5 | *N*<sub>seg</sub> × 32 × 16 |
| Max pooling |  | *N*<sub>seg</sub> × 16 × 16 |
| Convolution | 32 filters | *N*<sub>seg</sub> × 16 × 32 |
| ReLU |  | *N*<sub>seg</sub> × 16 × 32 |
| Batch normalization |  | *N*<sub>seg</sub> × 16 × 32 |
| Dropout | Rate 0.5 | *N*<sub>seg</sub> × 16 × 32 |
| Max pooling |  | *N*<sub>seg</sub> × 8 × 32 |
| Convolution | 64 filters | *N*<sub>seg</sub> × 8 × 64 |
| ReLU |  | *N*<sub>seg</sub> × 8 × 64 |
| Batch normalization |  | *N*<sub>seg</sub> × 8 × 64 |
| Global average pooling |  | *N*<sub>seg</sub> × 64 |
| LSTM | 128 units | *N*<sub>seg</sub> × 128 |
| Fully connected | 1 unit | *N*<sub>seg</sub> × 1 |

#### 3.3.3. Log-likelihood ratio estimation

The incremental log-likelihood ratio of the sensor data (*D*) at step *k* is

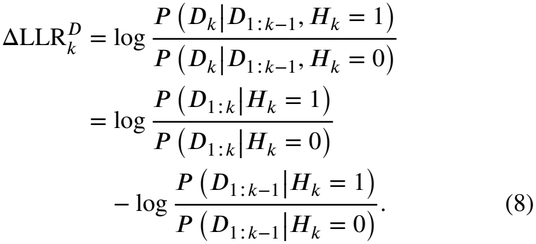

The second term conditions on *H*_*k*_ instead of *H*_*k*−1_. As the chain starts at its stationary distribution, and a stationary two-state Markov chain is reversible, the backward transition probabilities *P(H*_*k*−1_|*H*_*k*_) equal the forward transition probabilities in Equation (1). Expressing the second term in the cumulative log-likelihood ratio

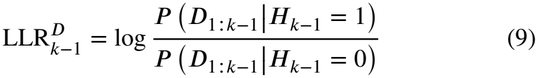

then yields

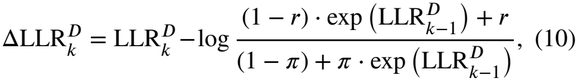

with 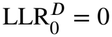, as no sensor data are available before the first step *k* = 1. The increment thus follows from the cumulative log-likelihood ratios at steps *k* and *k*−1, which were estimated from the output of the detection model as described next.

The network’s output logit *z*_*k*_ is not a calibrated log posterior odds: the class-balanced batches shift it by their class prior, and the focal loss, the architecture, and the training procedure can distort its scale and offset. The logits were therefore recalibrated by Platt scaling [37], a logistic recalibration with temperature *T*_c_ and bias *b*, fitted by maximum likelihood on 1,000 batches of the validation participants drawn in the same way as the training batches.

Assuming that this affine recalibration removes the distortion, the calibrated logit (*z*_*k*_ – *b)* /*T*_c_ estimates the log posterior odds of OHCA under the class prior of these batches, i.e., 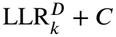, with 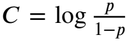 the log prior odds and *p* the fraction of OHCA segments in the batches. Hence,

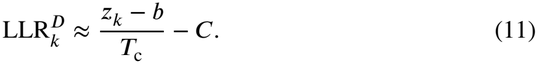

Substituting these estimates of 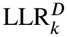 and 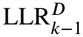 into Equation (10) gives the increment 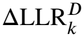, and thus the sensor evidence 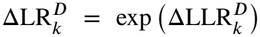 that enters the Bayes filter. With these exact increments and no policy evidence, the filter gives 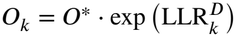.

#### 3.3.4. Extension of the sensor evidence

In this work, an alarm was counted as a true alarm whenever it started within the detection window, from 10 seconds before occlusion onset to 90 seconds after. As the occlusions are generally much shorter than 90 seconds, we opted for an artificial extension of the sensor-derived evidence until the end of the detection window by sampling the cumulative log-likelihood ratio 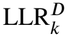 independently from a normal distribution with the mean and standard deviation of the 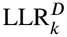 observed during the same simulated OHCA episode after its first 2 seconds, converted to 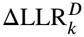 by Equation (10). The wearer could not respond during the extension.

To test whether the results depend on this choice, the robustness analyses (Section 3.10) instead modeled the extension as a random walk, in which the evidence can drift away from its level during the occlusion. Starting from the last 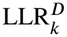 of the real occlusion, independent, zero-mean, normally distributed steps were added, with the standard deviation of the one-step changes in 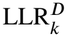 observed during the same simulated OHCA episode after its first 2 seconds. The result was converted to 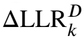 by Equation (10).

### 3.4. Alarm policies

We tested the EAGP policy (Section 3.4.2) and the baseline FDGP policy (Section 3.4.1), both built on the Bayes filter (Section 3.2) and operating in three states: the normal state, the local alarm state constituting the grace period, and the EMS alarm state.

#### 3.4.1. Fixed-Duration Grace Period policy

The FDGP policy followed the fixed-duration principle of current OHCA detection systems [10, 11] (Section 2.1), with a grace period independent of the detection stage. If the posterior odds *O*_*k*_ exceeded a threshold *τ*_LA_, the policy transitioned from the normal state to the local alarm state and a timer was started. Whenever *T*_GP_ seconds had passed without manual wearer cancellation, the policy transitioned to the EMS alarm state, which would notify the EMS. Wearer cancellation returned the policy to the normal state and introduced the incremental likelihood ratio of the wearer’s response (*R*), 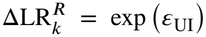 to account for the evidence against OHCA that the cancellation provided. For FDGP, the evidence provided to the Bayes filter was then 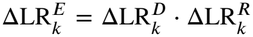. This assumes that the sources of evidence are conditionally independent given the cardiac state. The state machine of FDGP is shown in Figure 2.

**Figure 2.**
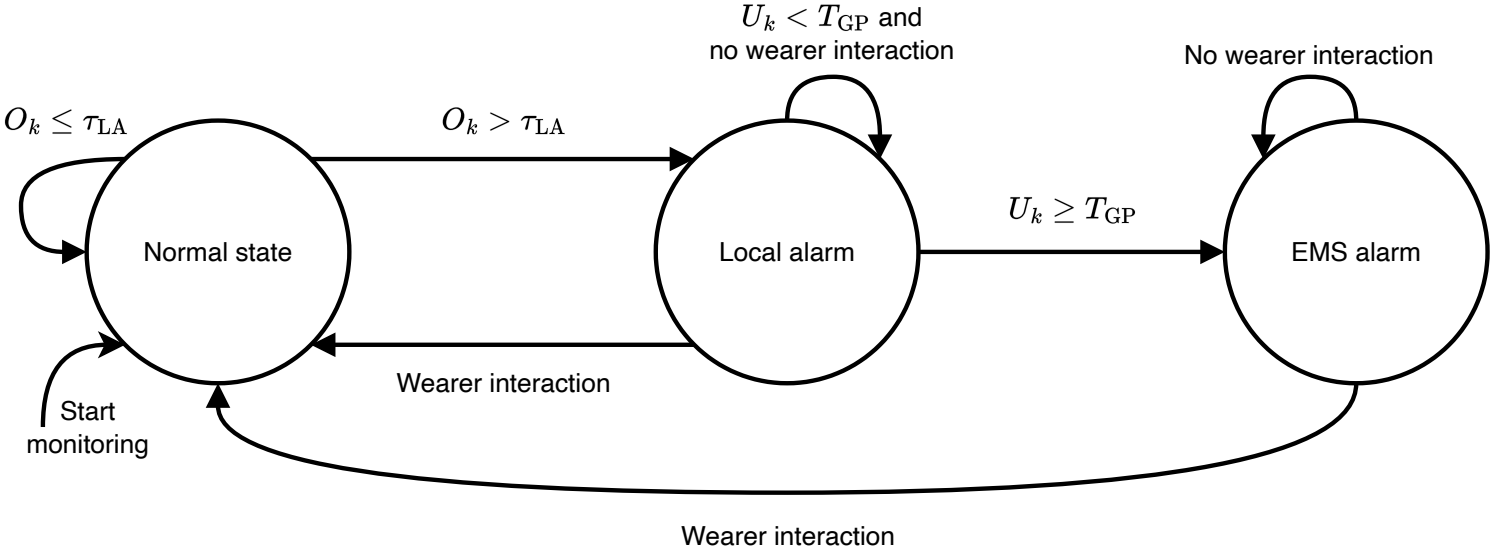
State machine of the FDGP policy. The system starts in the normal state and escalates/de-escalates based on the posterior odds *O*_*k*_ of the Bayes filter, a grace period timer *U*_*k*_, and wearer interaction.

Its decision variables were *τ*_LA_, *T*_GP_, and *ε*_UI_ (Table 3). The threshold was constrained to *O*^∗^ ≤ *τ*_LA_ ≤ *b*_↑_, as the posterior odds remain at *O*^∗^ without evidence, and a lower threshold would raise a local alarm without any evidence for OHCA. The global upper bound was set to *b*_↑_ = 10^10^ · *O*^∗^ = 157. The grace period duration *T*_GP_ was limited to 60 s, the range over which the response-time survival function was defined (Section 3.4.2). As wearer interaction can only be evidence against OHCA, *ε*_UI_ ≤ 0; at its lower bound of −30, a single interaction lowers the posterior odds by about 13 orders of magnitude, enough to bring even *b*_↑_ below *O*^∗^. This constraint was enforced by reparameterizing the threshold in log-space with the decision variable *x*_0_ ∈ [0, 1],

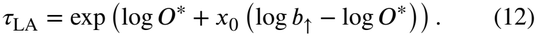

**Table 3.**
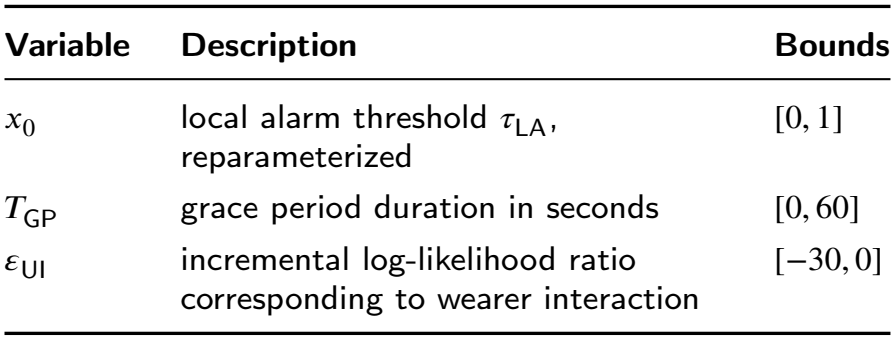
Decision variables for the FDGP policy.

#### 3.4.2. Evidence-Aware Grace Period policy

The newly proposed EAGP policy abandoned the independence of the detection stage and grace period, so that the duration of the grace period adapted to the accumulated evidence. The policy escalated to the local alarm state or EMS alarm state whenever the posterior odds *O*_*k*_ exceeded threshold *τ*_LA↑_ or *τ*_EMS↑_, respectively, and de-escalated to the local alarm or normal state if the posterior odds fell below *τ*_EMS↓_ or *τ*_LA↓_, respectively. If the posterior odds already exceeded *τ*_EMS↑_ when the local alarm started, the EMS alarm was raised at the same step. This allowed automatic cancellation of alarms, while the hysteresis between the upward and downward thresholds prevented oscillation due to noisy evidence. The hysteresis also left the optimizer room to disable de-escalation based on the posterior odds, by setting *τ*_LA↓_ and/or *τ*_EMS↓_ far below the odds reached, if de-escalation did not improve the objectives. As in FDGP, wearer interaction returned the policy to the normal state (Figure 3).

**Figure 3.**
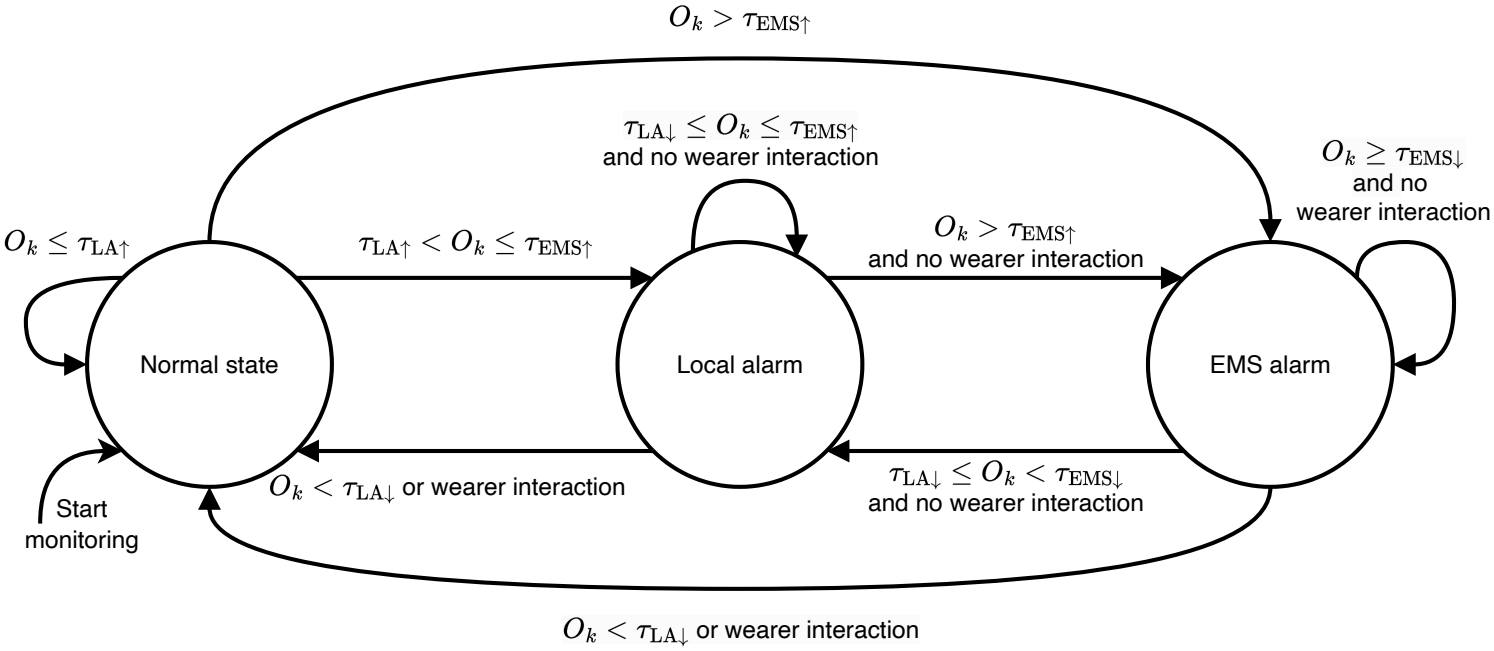
State machine of the EAGP policy. The system starts in the normal state and escalates/de-escalates based on the posterior odds *O*_*k*_ of the Bayes filter and wearer interaction.

As in FDGP, manual wearer cancellation introduced the evidence 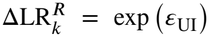. In contrast, continued non-response was treated as increasing evidence for OHCA, quantified with the survival function *S* of response times to tactile and audiotactile local alarms, as modeled in the BECA-S7 study [15]. While an alarm was active and the wearer had not responded, the incremental likelihood ratio of the non-response to the alarm (*A*) was

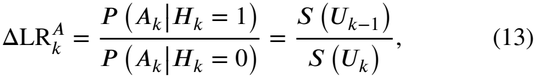

where *U*_*k*_ is the number of seconds since local alarm activation and *S*(*U*_*k*_) is the probability that a wearer had not yet canceled a false alarm *U*_*k*_ seconds after its activation. Non-response is certain in case of OHCA, i.e., *P (A*_*k*_|*H*_*k*_ = 1) = 1, and the probability of continued non-response to a false alarm follows from the survival function as *P*(*A*_*k*_|*H*_*k*_ = 0) = *S*(*U*_*k*_)/*S*(*U*_*k*−1_). The survival function was defined up to 60 seconds, cubically interpolated, and kept constant beyond 60 seconds, where 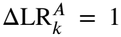.

In the step in which the wearer canceled, the non-response evidence was omitted, i.e., 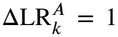, as the wearer had responded. The evidence provided to the Bayes filter was then 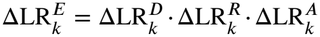, again assuming conditional independence given the cardiac state.

Its decision variables were *τ*_LA↓_, *τ*_LA↑_, *τ*_EMS↓_, *τ*_EMS↑_, and *ε*_UI_ (Table 4). The interaction evidence *ε*_UI_ was bounded as for FDGP, and the thresholds were constrained by the global bounds *b*_↓_ = 10^−15^ · *O*^∗^ = 1.57 · 10^−23^ and *b*_↑_ = 157:

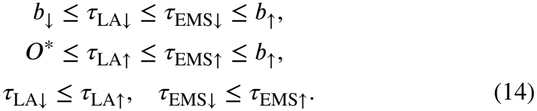

**Table 4.** Decision variables for the EAGP policy.

| **Variable** | **Description** | **Bounds** |
|---|---|---|
| *x*<sub>0</sub> | local alarm de-escalation threshold *τ*<sub>LA↓</sub>, reparameterized | [0, 1] |
| *x*<sub>1</sub> | local alarm escalation threshold *τ*<sub>LA↑</sub>, reparameterized | [0, 1] |
| *x*<sub>2</sub> | EMS alarm de-escalation threshold *τ*<sub>EMS↓</sub>, reparameterized | [0, 1] |
| *x*<sub>3</sub> | EMS alarm escalation threshold *τ*<sub>EMS↑</sub>, reparameterized | [0, 1] |
| *ε*<sub>UI</sub> | incremental log-likelihood ratio corresponding to wearer interaction | [−30, 0] |

As for FDGP, these constraints were enforced by reparameterizing the thresholds in log-space with decision variables *x*_0_, …, *x*_3_ ∈ [0, 1]:

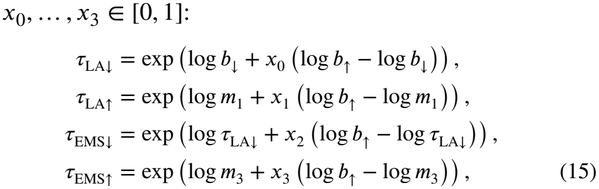

with *m*_1_ = max (*τ*_LA↓_, *O*^∗^) and *m*_3_ = max (*τ*_LA↑_, *τ*_EMS↓_).

### 3.5. Multi-objective optimization of decision variables

For both alarm policies, the decision variables were simultaneously optimized for five objectives (Table 5): local alarm sensitivity (LA-Se), false local alarm rate (LA-FAR), EMS alarm sensitivity (EMSA-Se), false EMS alarm rate (EMSA-FAR), and arrest-to-alert time (AA-time). These objectives cover the stakes of both the wearer and the EMS. The decision variables were optimized on the validation participants using U-NSGA-III [34] with a population size of 80, as implemented in *pymoo* 0.6.1.5 [38]. This evolutionary algorithm searches the decision space for the Pareto set: the solutions for which no objective can be improved without worsening another. Their images in the objective space, which we call operating points, form the Pareto front. Solutions without any EMS detection, whose AA-time is undefined, or with any objective outside the clinical box (Table 5) were infeasible. Optimization stopped when the hypervolume of the operating points of all feasible solutions found so far, measured in the normalized objective space (Section 3.8), had not improved by 10^−4^ or more for ten consecutive generations. The reference directions (80) were generated by the energy method [39], with Latin hypercube initialization, simulated binary crossover (*η* = 1, probability 0.7), polynomial mutation (*η* = 1), and elimination of duplicate solutions. Both policies used the same random seed. The validation Pareto set of each run was extracted from all feasible solutions evaluated over all generations, keeping one solution per operating point. Re-evaluating this set on the test participants yielded the test Pareto front, representing the trade-offs each policy achieved on unseen participants. Test operating points outside the clinical box or without an EMS detection were excluded from the summary indicators and the attainment analysis (Sections 3.8 and 3.9).

**Table 5.** Performance metrics used as optimization objectives. An emergency medical services (EMS) alarm was counted as a detection only if its local alarm also started within the detection window, and otherwise as a false alarm. Operating points outside the clinical box were considered clinically irrelevant.

| **Metric** | **Abbreviation** | **Meaning** | **Better** | **Clinical box** |
|---|---|---|---|---|
| Local alarm sensitivity | LA-Se | Proportion of cardiac arrests that trigger a local alarm | Higher | 0–100% |
| False local alarm rate | LA-FAR | Number of false local alarms per monitored day | Lower | 0–10 per day |
| EMS alarm sensitivity | EMSA-Se | Proportion of cardiac arrests for which the EMS is alerted | Higher | 0–100% |
| False EMS alarm rate | EMSA-FAR | Number of false EMS alarms per monitored day | Lower | 0–10 per day |
| Arrest-to-alert time | AA-time | Mean time from cardiac arrest onset to EMS alert, over detected arrests | Lower | −10 to 90 s |

Each candidate solution, i.e., a set of decision variable values, was evaluated by simulating the full Bayesian pipeline across all validation data. For every local alarm starting outside an occlusion, a wearer response time was sampled from the BECA-S7 response time distribution by inverse transform sampling from 1 − *S* (*t*). To account for the variability of response times, each record was simulated with *N*_rep_ = 100 stochastic replications. Both policies used the same sequence of random response-time draws per record and replication. As annotated occlusions and their extensions represent OHCA, during which a real wearer would be unconscious, the wearer could not respond during them. Sensitivities and false alarm rates were aggregated by summing event counts across records and replications, e.g.,

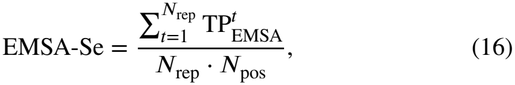

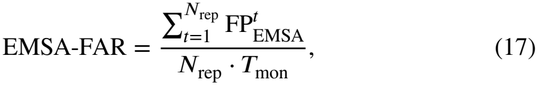

with TP^*t*^ and FP^*t*^ the true and false alarms in replication *t, N*_pos_ the number of records ending in an occlusion, and *T*_mon_ the event-free monitored time. The AA-time was averaged over all detected arrests of all replications.

### 3.6. Cross-validation

The alarm policies were assessed with repeated 10-fold cross-validation at the participant level. In each of ten repetitions, the 60 participants were randomly partitioned into ten folds (*K* = 10) of six participants each, stratified by their number of included occlusions so that all folds held similar numbers of occlusions. Each fold served once as the test set, giving 100 splits in total. In each split, the remaining 54 participants were divided into 36 training and 18 validation participants, stratified in the same way.

Because the training data of different splits overlap, the results of the splits are not independent, and an ordinary paired *t*-test would underestimate the variance. All paired difference tests described below were therefore corrected for repeated k-fold variance [40, 41], i.e., SE^2^ = (1/*n* + 1/(*K* − 1)) *σ*^2^, where SE^2^ is the squared standard error of the mean paired difference, *n* = 100 the total number of splits, and *σ*^2^ the variance of the paired differences across splits, yielding a correction factor of 1/*n* + 1/(*K* − 1) = 0.121.

### 3.7. Clinical performance analysis

Because the policies differ in their handling of wearer feedback and grace periods, we hypothesized that their differences would mainly appear in how AA-time trades off against EMSA-Se, EMSA-FAR, or both. To test and quantify these differences, we compared the policies’ trade-off between AA-time and EMSA-FAR, given EMSA-Se ≥ 60%, 80%, or 95%. These constraints limited confounding by the other objectives, leaving the main question: *if EMS must be alerted within X seconds of cardiac arrest, how few false EMS alarms can each policy achieve?* In each of these slices of the objective space, the best validation solution meeting the constraints was selected per split and grid point and evaluated on the test participants, even if it violated a constraint there. We assessed the paired difference between the policies’ AA-time vs. EMSA-FAR curves with a two-sided simultaneous 95% confidence band over the full AA-time range (0–90 s, in steps of 0.5 s), using a single-step max-|*t*| procedure [42]. Because false alarm rates differ multiplicatively and can be zero, the paired difference was taken on the log ratio, log_10_ [(*F*_FDGP_ + 0.001) / (*F*_EAGP_ + 0.001)], with *F* the EMSA-FAR in alarms/day and positive values favoring EAGP. At each grid point, the paired per-split difference was standardized with the corrected repeated k-fold variance. The critical value *c* was the 95th percentile of the maximum |*t*| over the grid under the null hypothesis, obtained from 100,000 simulated draws. A policy was considered significantly better at every grid point where the confidence band of the difference excluded zero in its favor. Because the band holds for all grid points simultaneously, it controls the family-wise error rate, i.e., the probability of falsely declaring a difference at any grid point, at 5%. A split contributed no value at a grid point if no validation solution met the constraints there, or if the selected solution detected no arrest with an EMS alarm on test data. Grid points were tested only where both policies had a value in at least half of the splits and in at least three splits jointly.

The same procedure was applied to the AA-time vs. EMSA-Se slice at EMSA-FAR ≤ 0.1, 1, and 10 alarms/day, testing the paired difference in AA-time (seconds) to answer: *to detect at least X% of cardiac arrests, how soon after the arrest can each policy alert the EMS?* The EMSA-Se vs. EMSA-FAR slices at AA-time ≤ 20, 30, and 90 s were tested on the paired difference in EMSA-Se (percentage points) to answer: *if X false EMS alarms per day are acceptable, what percentage of cardiac arrests does each policy detect?* Finally, the unconstrained LA-Se vs. LA-FAR slice was tested on the paired difference in LA-Se (percentage points) to check for differences in local alarm behavior. For these slices, the EMSA-FAR and LA-FAR grids covered 0 and 0.001–10 alarms/day (20 points per decade on a logarithmic scale), and the EMSA-Se grid covered 50–100% in steps of 1%.

### 3.8. Summary indicator performance analysis

We also evaluated indicators that summarize the overall quality of each split’s and policy’s test Pareto front. We first turned the objective space into a minimization problem by sign-flipping LA-Se and EMSA-Se, and mapped LA-FAR and EMSA-FAR to a logarithmic space log_10_ (FAR + 0.001) in alarms/day. Only test operating points inside the clinical box with an EMS detection were used. All objectives were then normalized to unit intervals using the clinical box.

The primary confirmatory analysis compared the hypervolume (HV) [43], the size of the objective space dominated by a front. Hypervolume was estimated using the WFG algorithm [44] with the clinical nadir as the reference. We tested the one-sided hypothesis that EAGP achieves a higher hypervolume than FDGP (*H*_1_ : HV_EAGP_ *>* HV_FDGP_; *H*_0_ : HV_EAGP_ ≤ HV_FDGP_) with a corrected repeated k-fold paired sample t-test (*α* = 0.05, *n* − 1 = 99 degrees of freedom) [40, 41]. The mean paired difference 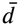 was reported with a 95% confidence interval (CI) from the same corrected variance. Normality of the per-split differences was assumed, not tested.

As secondary confirmatory analyses, we compared the policies on four complementary indicators in the same normalized objective space [45]:

- The size-matched coverage (C-)metric, with both fronts subsampled to equal size, gives the fraction of one front’s operating points weakly dominated by at least one operating point of the other front [43], measuring how often one policy’s operating points are better than the other’s.
- The R2 indicator, calculated with the weighted Chebyshev utility with 1,000 Dirichlet-distributed directions, scores each front by the utility of its best operating point for a given weighting of the objectives, averaged over the weightings [46].
- Inverted generational distance plus (IGD+) measures how close and well-spread a set of operating points is compared to the joint Pareto front of both policies [47].
- The additive *ε*-indicator measures the worst-case gap between two fronts: how much one front must improve to dominate the other [48].

Each was tested one-sided (EAGP better than FDGP) with the same t-test. To control the family-wise error rate across all five tests, the secondary indicators were tested only if the primary hypervolume comparison was significant (serial gatekeeping), with Holm–Bonferroni correction across the four at the full significance level [49].

### 3.9. Empirical attainment analysis

To show where in the objective space the two policies differ, we computed the difference between the first-order empirical attainment functions (EAFs) of their test Pareto fronts over the 100 splits, an approach also used to analyze optimization algorithms [50]. For each pair of objectives, the test Pareto front of each split was projected onto the two objectives, restricted to the operating points inside the clinical box with an AA-time, and reduced to its non-dominated operating points. The EAF of a policy at a point in this plane is the fraction of splits whose projected front attains the point, that is, contains at least one operating point that is at least as good in both objectives. The EAF difference is the EAF of FDGP minus that of EAGP at each point. This analysis is descriptive and was not tested statistically.

### 3.10. Sensitivity and robustness analyses

The main analysis rests on one analysis choice and two modeling assumptions, and we checked whether its conclusions depend on them. The analysis choice is the normalization of the objective space for the summary indicators. As the clinical box sets the scale of each objective, a sensitivity analysis recomputed the indicators with the objectives normalized to the observed range of the test operating points over all splits and both policies (Section 3.8). The two modeling assumptions concern the simulated data. First, as the real occlusions are short, much of the detection window relies on the synthetic extension of the sensor evidence (Section 3.3.4). In the first of three robustness variants, this extension was a random walk. Second, the wearer responses were simulated with the survival function *S* estimated in the separate, small BECA-S7 study (Section 3.4.2). The other two variants replaced *S* with its lower and upper 95% confidence limits, which represent faster and slower wearer responses, respectively, both in sampling the response times of the simulated wearers and in the non-response evidence of EAGP. For each variant, each split’s test Pareto set was re-simulated on its test participants with the same random draws and replications as in the main analysis, without re-optimizing the policies. The hypervolume, the secondary indicators, and the AA-time vs. EMSA-FAR slices at EMSA-Se ≥ 60% and 80% were then tested as in the main analysis.

### 3.11. Mechanism analysis

To identify which difference between the policies drives the results, we selected one solution per split and policy at the same clinical requirements: the solution with the lowest EMSA-FAR with EMSA-Se ≥ 80% and AA-time ≤ 30 s on the validation front. This solution was re-simulated on its test participants, using the same recordings, random draws, and replications as in the main analysis, without re-tuning. First, whenever a local alarm started, we continued a copy of the simulation in which the wearer did not respond and recorded when the EMS alarm was raised, up to 60 seconds later. The time to the EMS alarm was estimated with a Kaplan–Meier estimator, censoring alarms at the end of the record, and summarized as the restricted mean over the first 60 seconds. For each split, we computed the difference in mean time to the EMS alarm between false and true arrest alarms (zero by design for FDGP), and tested whether it exceeded zero for EAGP with a one-sided corrected repeated k-fold t-test. This assessed whether EAGP adapted its grace period to the accumulated evidence. Second, we counted the splits in which EAGP canceled a false local alarm automatically. Times were summarized as the median and interquartile range (IQR) over splits.

## 4. Results

### 4.1. Analysis datasets

Of 104 BECA-S1 participants, 60 were included, contributing 784 occlusions (Figure 4). The dataset comprised 4,143 records and 7,507 hours of event-free signal. After segmentation, participants contributed a median of 13.5 included occlusions (IQR 9–16). Occlusion duration varied because participants often deviated from the intended duration of 20 s (median 15.2 s, IQR 12.6–18.9; range 10.0–55.9). As participants contributed different numbers of occlusions and monitoring hours, the size of the training, validation, and test sets varied between the 100 splits (Table 6). Participant characteristics are shown in Table 7.

**Figure 4.**
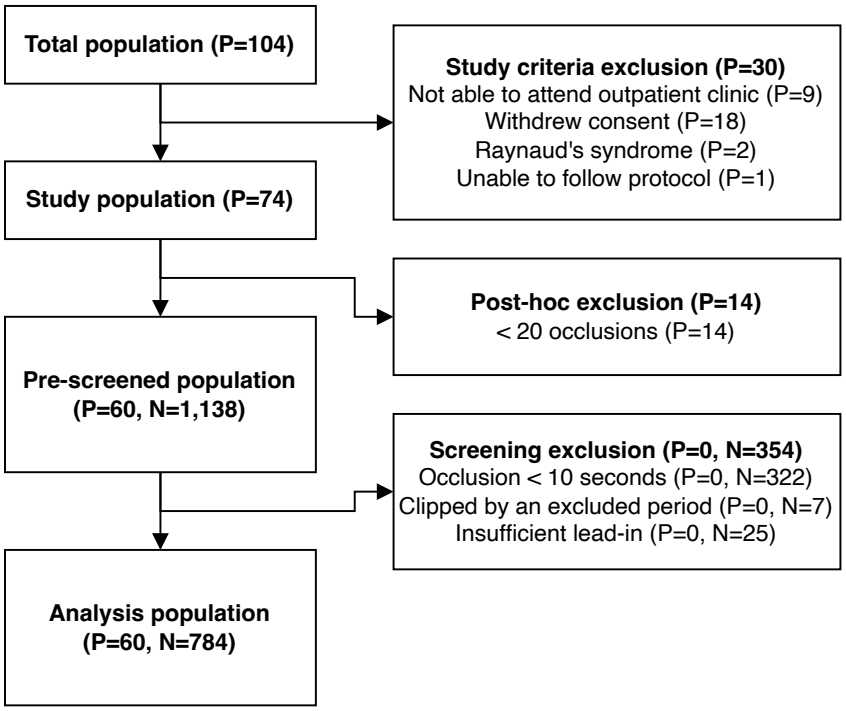
Flow chart of the BECA-S1 study population. *P* indicates the number of participants and *N* the number of annotated occlusions.

**Table 6.** Number of records ending in an occlusion *N*_pos_ and event-free monitored time *T*_mon_ in the training, validation, and test sets, as median (interquartile range) over the 100 splits.

| **Set** | **Participants** | *N*<sub>**pos**</sub> | *T*<sub>**mon**</sub> **(days)** |
|---|---|---|---|
| Training | 36 | 471 (468–474) | 188.0 (184.0–190.6) |
| Validation | 18 | 236 (233–237) | 93.9 (91.6–97.0) |
| Test | 6 | 78 (74–82) | 31.2 (29.4–33.6) |

**Table 7.** Participant characteristics of the BECA-S1 analysis population. Skin tone is reported using the Fitzpatrick scale (I–VI; VI was not observed). Body mass index (BMI) categories follow the World Health Organization. Age was calculated at the date of the study procedure. Continuous characteristics are also given as median and interquartile range (IQR).

| **Characteristic** | **Category** | **n (%) / Median (IQR)** |
|---|---|---|
| **Sex (self-reported)** | Male | 50 (83.3%) |
|  | Female | 10 (16.7%) |
| **Age, years** | < 30 | 9 (15.0%) |
|  | 30–39 | 8 (13.3%) |
|  | 40–49 | 12 (20.0%) |
|  | 50–59 | 15 (25.0%) |
|  | ≥ 60 | 16 (26.7%) |
|  | *Median (IQR)* | *51 (39–60)* |
| **Skin tone (Fitzpatrick)** | I | 3 (5.0%) |
|  | II | 24 (40.0%) |
|  | III | 16 (26.7%) |
|  | IV | 13 (21.7%) |
|  | V | 4 (6.7%) |
| **BMI, kg/m<sup>2</sup>** | Normal (18.5–24.9) | 26 (43.3%) |
|  | Overweight (25.0–29.9) | 20 (33.3%) |
|  | Obese (≥ 30) | 14 (23.3%) |
|  | *Median (IQR)* | *25.2 (23.6–29.1)* |
| **Wrist circumference, cm** | < 17.0 | 7 (11.7%) |
|  | 17.0–18.4 | 36 (60.0%) |
|  | ≥ 18.5 | 17 (28.3%) |
|  | *Median (IQR)* | *17.8 (17.0–18.5)* |

The simulated wearer responses relied on the second dataset, the BECA-S7 study. The published survival curve was based on the 280 tactile and audiotactile alarms of 25 participants; one of the 26 participants was excluded for missing demographic data. Their characteristics are shown in Table 8.

**Table 8.**
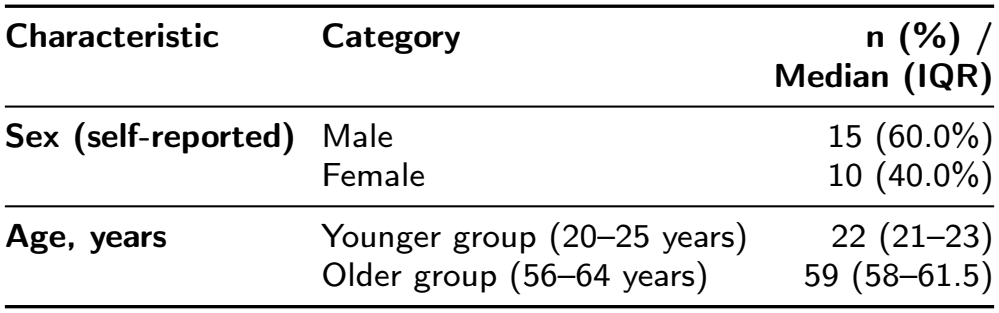
Participant characteristics of the BECA-S7 analysis population. The younger and older age groups were defined by the study design. Age is given as median and interquartile range (IQR).

### 4.2. Clinical performance

Figures 5–8 compare the policies on one objective while the others are constrained, and Table 9 gives the corresponding simultaneous tests. FDGP was never significantly better than EAGP. At equal AA-time, EAGP raised fewer false EMS alarms than FDGP: 43–81% fewer at EMSA-Se ≥ 60%, over AA-times of 8.5–47 s, and 55–84% fewer at EMSA-Se ≥ 80%, over 8.5–46 s (Figure 5).

**Figure 5.**
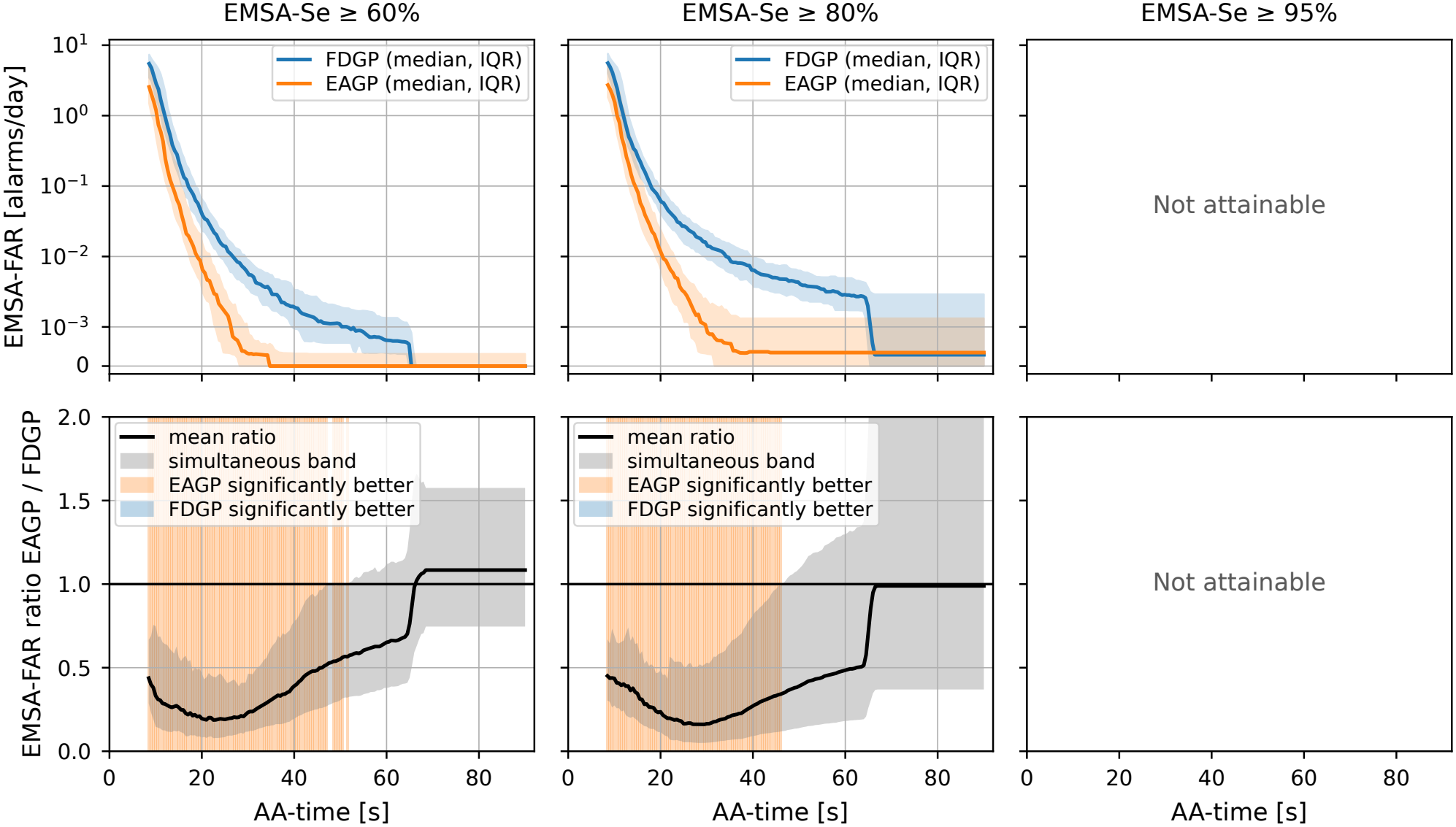
AA-time vs. EMSA-FAR curves for different constraints on EMSA-Se, including simultaneous band testing on the difference between the FDGP and EAGP policies. Each curve point is the test value of the validation solution chosen per split and grid point; splits without a feasible validation solution at a grid point are missing there. Curves show the median and interquartile range (IQR) over the splits. The constraint EMSA-Se ≥ 95% was part of the analysis plan but was not attainable by both policies in enough splits. In the lower panels, unshaded areas mark differences that were not significant or not tested.

**Figure 6.**
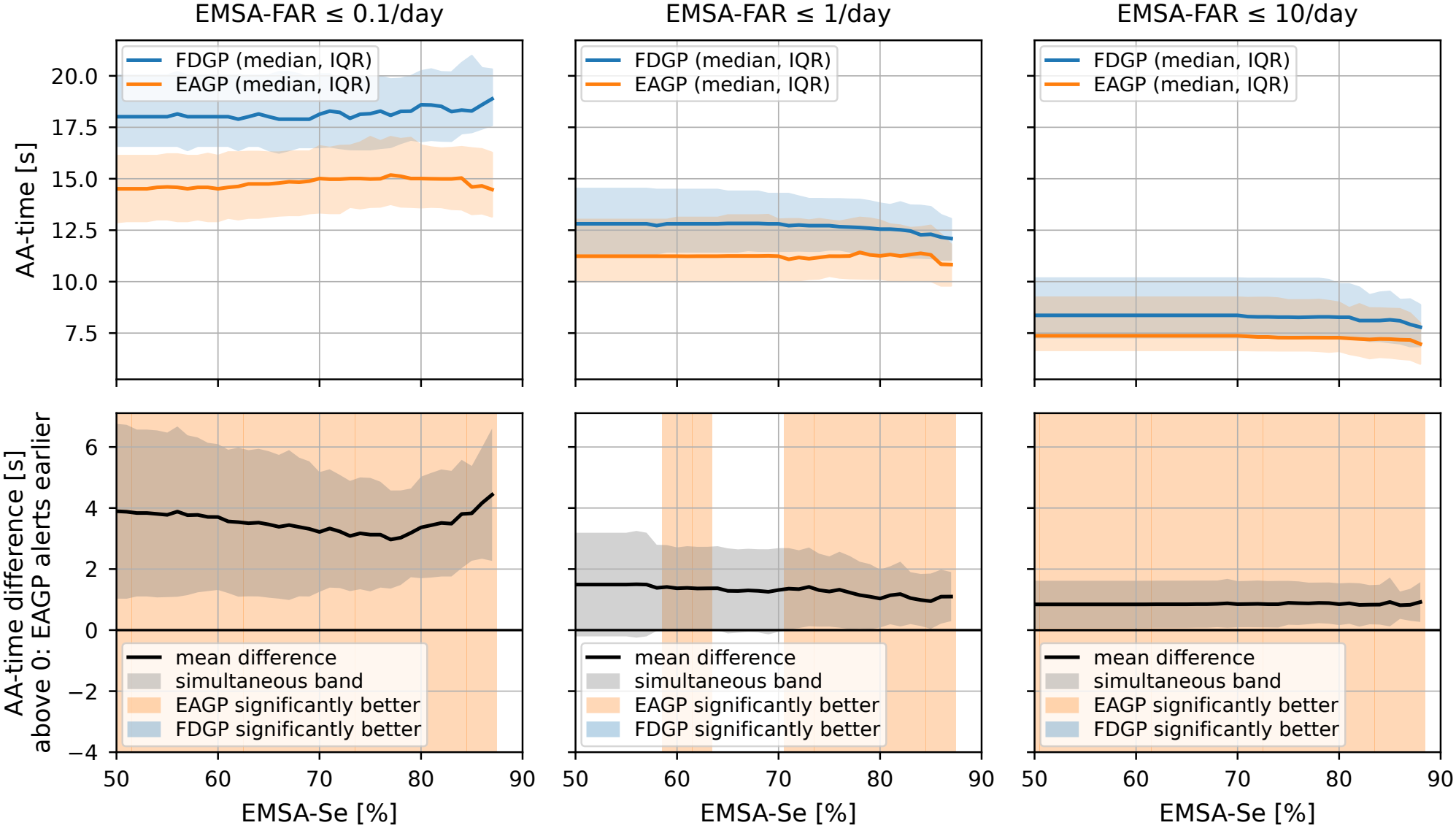
AA-time vs. EMSA-Se curves for different constraints on EMSA-FAR (≤ 0.1, 1, and 10 alarms per day), including simultaneous band testing on the difference between the FDGP and EAGP policies. Curves show the median and interquartile range (IQR) over the splits. In the lower panels, unshaded areas mark differences that were not significant or not tested.

**Figure 7.**
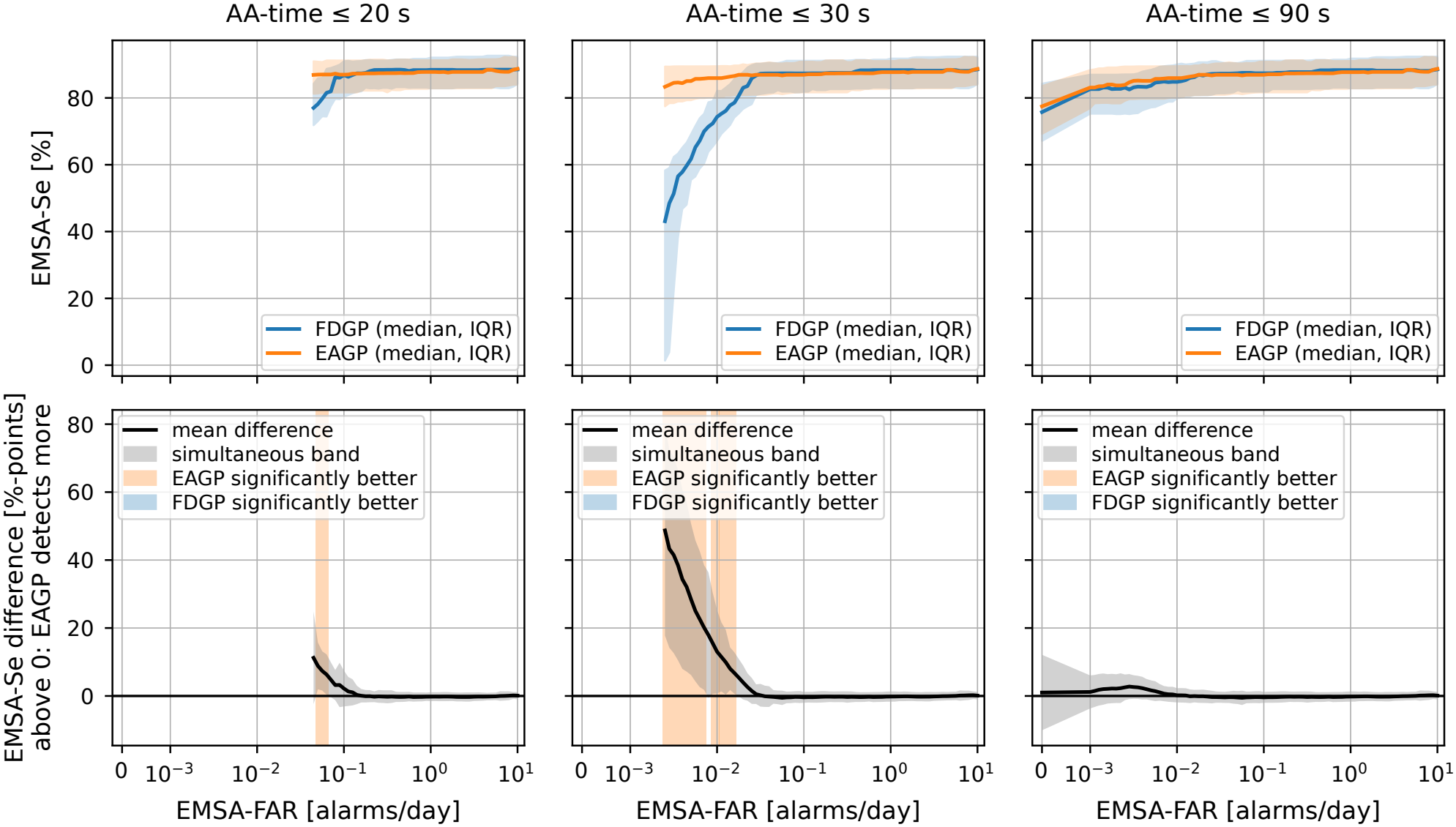
EMSA-Se vs. EMSA-FAR curves for different constraints on AA-time (≤ 20, 30, and 90 seconds), including simultaneous band testing on the difference between the FDGP and EAGP policies. Curves show the median and interquartile range (IQR) over the splits. In the lower panels, unshaded areas mark differences that were not significant or not tested.

**Figure 8.**
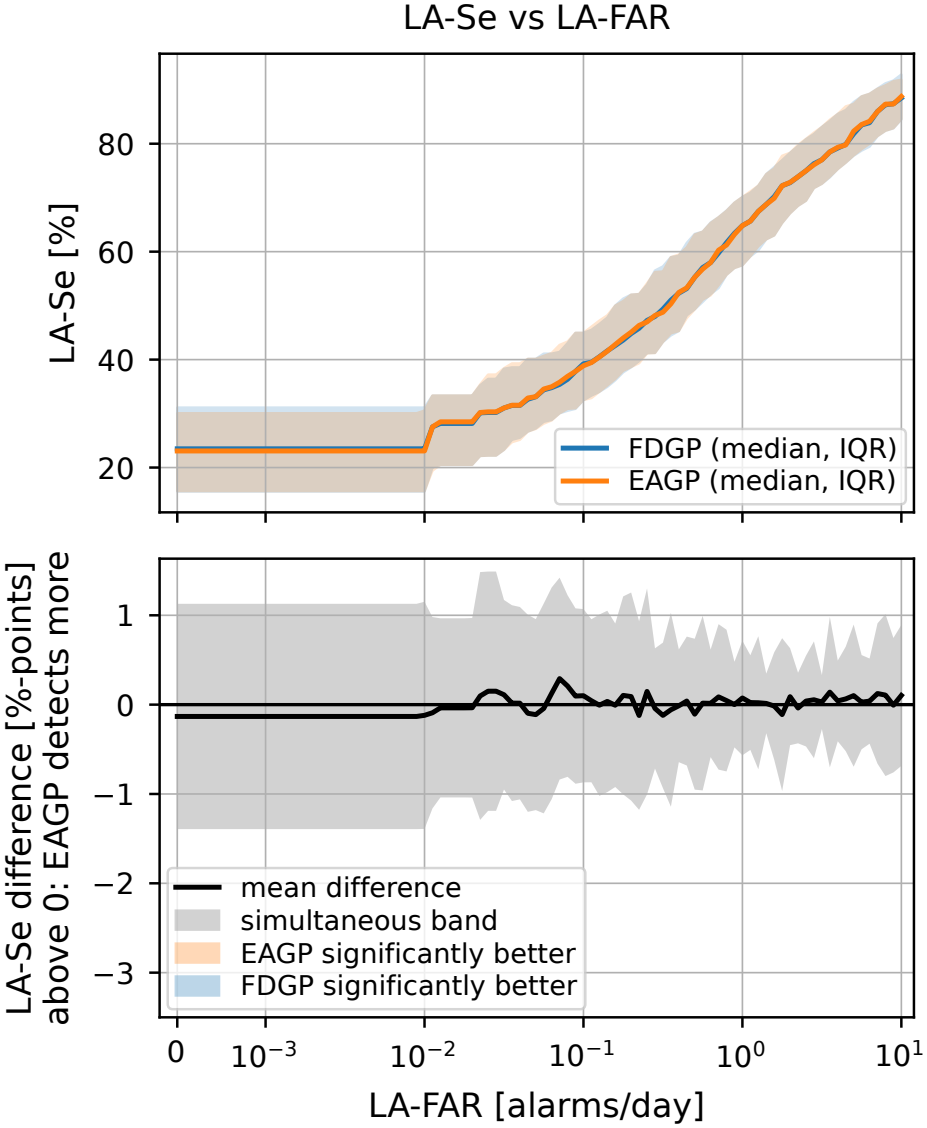
LA-Se vs. LA-FAR curves, including simultaneous band testing on the difference between the FDGP and EAGP policies. Curves show the median and interquartile range (IQR) over the splits. In the lower panels, unshaded areas mark differences that were not significant or not tested.

**Table 9.**
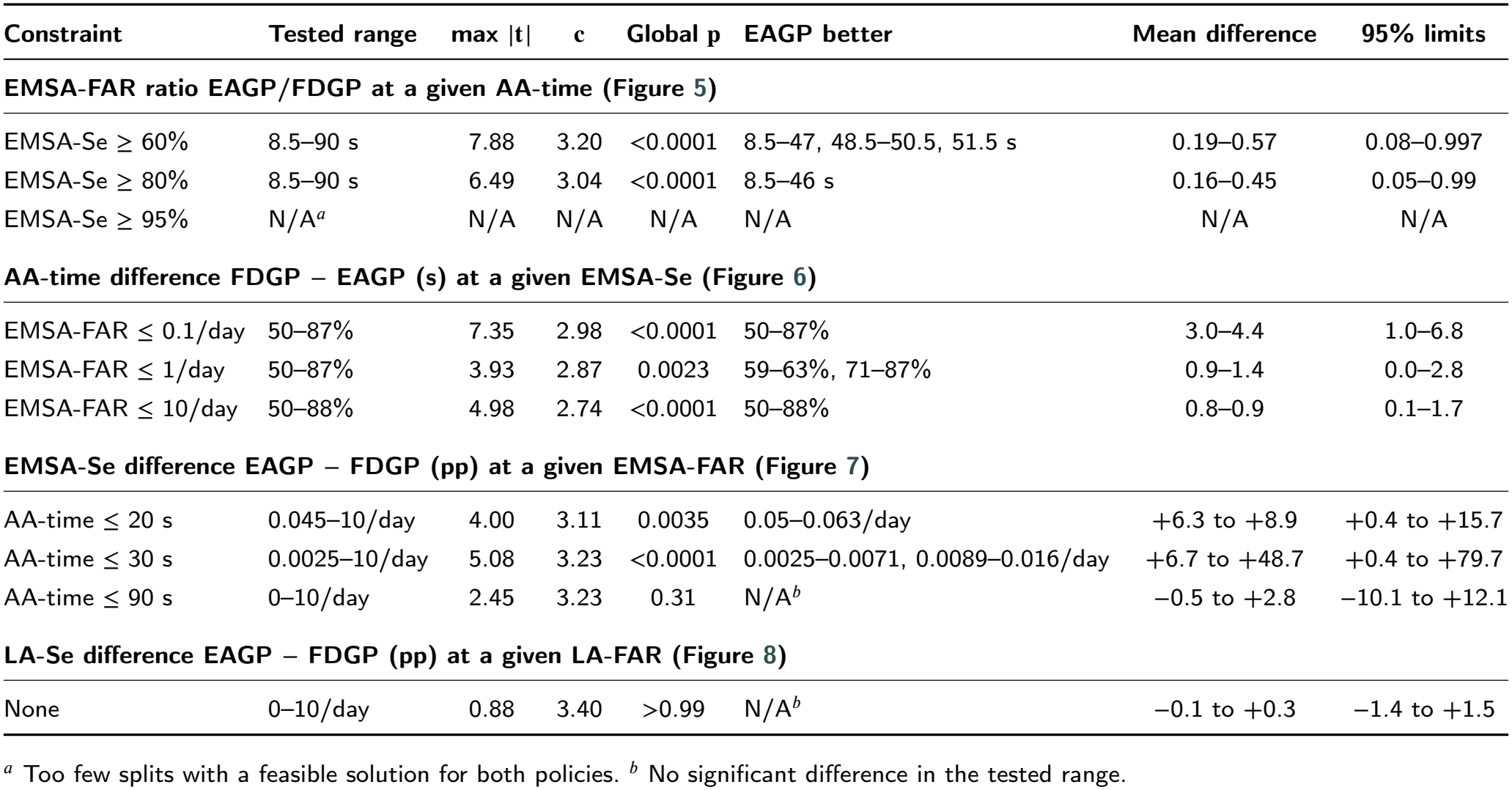
Simultaneous tests of the differences between the FDGP and EAGP policies in Figures 5–8, with sensitivity differences in percentage points (pp). Mean differences and 95% limits are given over the range where EAGP was significantly better, or over the full tested range if there was none. max |*t*|: largest absolute standardized paired difference over the tested range; *c*: critical value of the simultaneous band; global *p*: probability of a max |*t*| at least this large under the null hypothesis.

| **Constraint** | **Tested range** | **max \|t\|** | **c** | **Global p** | **EAGP better** | **Mean difference** | **95% limits** |
|---|---|---|---|---|---|---|---|
| **EMSA-FAR ratio EAGP/FDGP at a given AA-time (Figure 5)** |  |  |  |  |  |  |  |
| EMSA-Se ≥ 60% | 8.5–90 s | 7.88 | 3.20 | <0.0001 | 8.5–47, 48.5–50.5, 51.5 s | 0.19–0.57 | 0.08–0.997 |
| EMSA-Se ≥ 80% | 8.5–90 s | 6.49 | 3.04 | <0.0001 | 8.5–46 s | 0.16–0.45 | 0.05–0.99 |
| EMSA-Se ≥ 95% | N/A<sup>*a*</sup> | N/A | N/A | N/A | N/A | N/A | N/A |
| **AA-time difference FDGP – EAGP (s) at a given EMSA-Se (Figure 6)** |  |  |  |  |  |  |  |
| EMSA-FAR ≤ 0.1/day | 50–87% | 7.35 | 2.98 | <0.0001 | 50–87% | 3.0–4.4 | 1.0–6.8 |
| EMSA-FAR ≤ 1/day | 50–87% | 3.93 | 2.87 | 0.0023 | 59–63%, 71–87% | 0.9–1.4 | 0.0–2.8 |
| EMSA-FAR ≤ 10/day | 50–88% | 4.98 | 2.74 | <0.0001 | 50–88% | 0.8–0.9 | 0.1–1.7 |
| **EMSA-Se difference EAGP – FDGP (pp) at a given EMSA-FAR (Figure 7)** |  |  |  |  |  |  |  |
| AA-time ≤ 20 s | 0.045–10/day | 4.00 | 3.11 | 0.0035 | 0.05–0.063/day | +6.3 to +8.9 | +0.4 to +15.7 |
| AA-time ≤ 30 s | 0.0025–10/day | 5.08 | 3.23 | <0.0001 | 0.0025–0.0071, 0.0089–0.016/day | +6.7 to +48.7 | +0.4 to +79.7 |
| AA-time ≤ 90 s | 0–10/day | 2.45 | 3.23 | 0.31 | N/A<sup>*b*</sup> | −0.5 to +2.8 | −10.1 to +12.1 |
| **LA-Se difference EAGP – FDGP (pp) at a given LA-FAR (Figure 8)** |  |  |  |  |  |  |  |
| None | 0–10/day | 0.88 | 3.40 | >0.99 | N/A<sup>*b*</sup> | −0.1 to +0.3 | −1.4 to +1.5 |

<sup>*a*</sup> Too few splits with a feasible solution for both policies. <sup>*b*</sup> No significant difference in the tested range.

EAGP also alerted the EMS earlier at equal EMS alarm sensitivity, by 3.0–4.4 s at all tested sensitivities when false EMS alarms were limited to 0.1/day and by about 1 s at higher false alarm rates (Figure 6). Similarly, at low false EMS alarm rates, it detected more arrests with an EMS alarm when the AA-time was limited to 20 or 30 s, by up to 48.7 percentage points, but not without this limit (Figure 7). In contrast, local alarm sensitivity did not differ at any local false alarm rate (Figure 8).

### 4.3. Indicator performance

In the primary confirmatory analysis, the median hypervolume was 0.170 for FDGP and 0.182 for EAGP. The mean paired difference was 0.0098 in favor of EAGP (corrected 95% CI: 0.0059 to 0.0137, *p <* 0.0001). In the secondary confirmatory analysis, all four indicators were significantly better for EAGP: the C-metric, IGD+, and the additive *ε*-indicator (Holm-adjusted *p <* 0.0001) and the R2 indicator (Holm-adjusted *p* = 0.0016; Table 10).

**Table 10.** Summary indicators of the FDGP and EAGP policies over 100 cross-validation splits, including the inverted generational distance plus (IGD+), as median and interquartile range (IQR) and as mean difference with its 95% confidence interval (CI). The *p*-values of the secondary indicators are Holm-adjusted.

| **Indicator** | **FDGP, median (IQR)** | **EAGP, median (IQR)** | **Difference (95% CI)** | **p** |
|---|---|---|---|---|
| Hypervolume | 0.170 (0.134–0.214) | 0.182 (0.140–0.224) | 0.0098 (0.0059–0.0137) | <0.0001 |
| C-metric<sup>*a*</sup> | 0.016 (0.009–0.029) | 0.483 (0.361–0.570) | 0.4434 (0.3308–0.5560) | <0.0001 |
| R2 | 0.117 (0.108–0.125) | 0.115 (0.106–0.122) | 0.0027 (0.0009–0.0044) | 0.0016 |
| IGD+ | 0.025 (0.022–0.030) | 0.003 (0.002–0.003) | 0.0237 (0.0189–0.0285) | <0.0001 |
| *ε*-indicator<sup>*b*</sup> | 0.139 (0.121–0.152) | 0.043 (0.035–0.055) | 0.0981 (0.0550–0.1411) | <0.0001 |

<sup>*a*</sup> The policy columns give *C* (FDGP, EAGP) and *C* (EAGP, FDGP), the proportion of the other policy’s operating points that is weakly dominated; the improvement is *C* (EAGP, FDGP) − *C* (FDGP, EAGP).
<sup>*b*</sup> The policy columns give *I* (FDGP → EAGP) and *I* (EAGP → FDGP), the smallest shift needed for one policy’s front to weakly dominate the other’s.

### 4.4. Empirical attainment analysis

Whereas the summary indicators condense each test Pareto front into a single number, the EAF differences show where in the objective space the fronts of the two policies differed (Figure 9). The largest differences occurred in the AA-time vs. EMSA-FAR projection, where EAGP attained combinations of short AA-time and low EMSA-FAR in up to about two thirds of the splits more than FDGP, consistent with the clinical performance analysis. In the AA-time vs. EMSA-Se projection, EAGP more often attained short AA-times, in up to about a quarter more of the splits. In the EMSA-Se vs. EMSA-FAR projection, EAGP attained high EMSA-Se at very low EMSA-FAR in up to about a fifth more of the splits, in line with its higher EMSA-Se at low EMSA-FAR in that slice, whereas FDGP attained other regions in at most 6% more of the splits. The LA-Se vs. LA-FAR projection showed only small differences in either direction (at most 5% of the splits).

**Figure 9.**
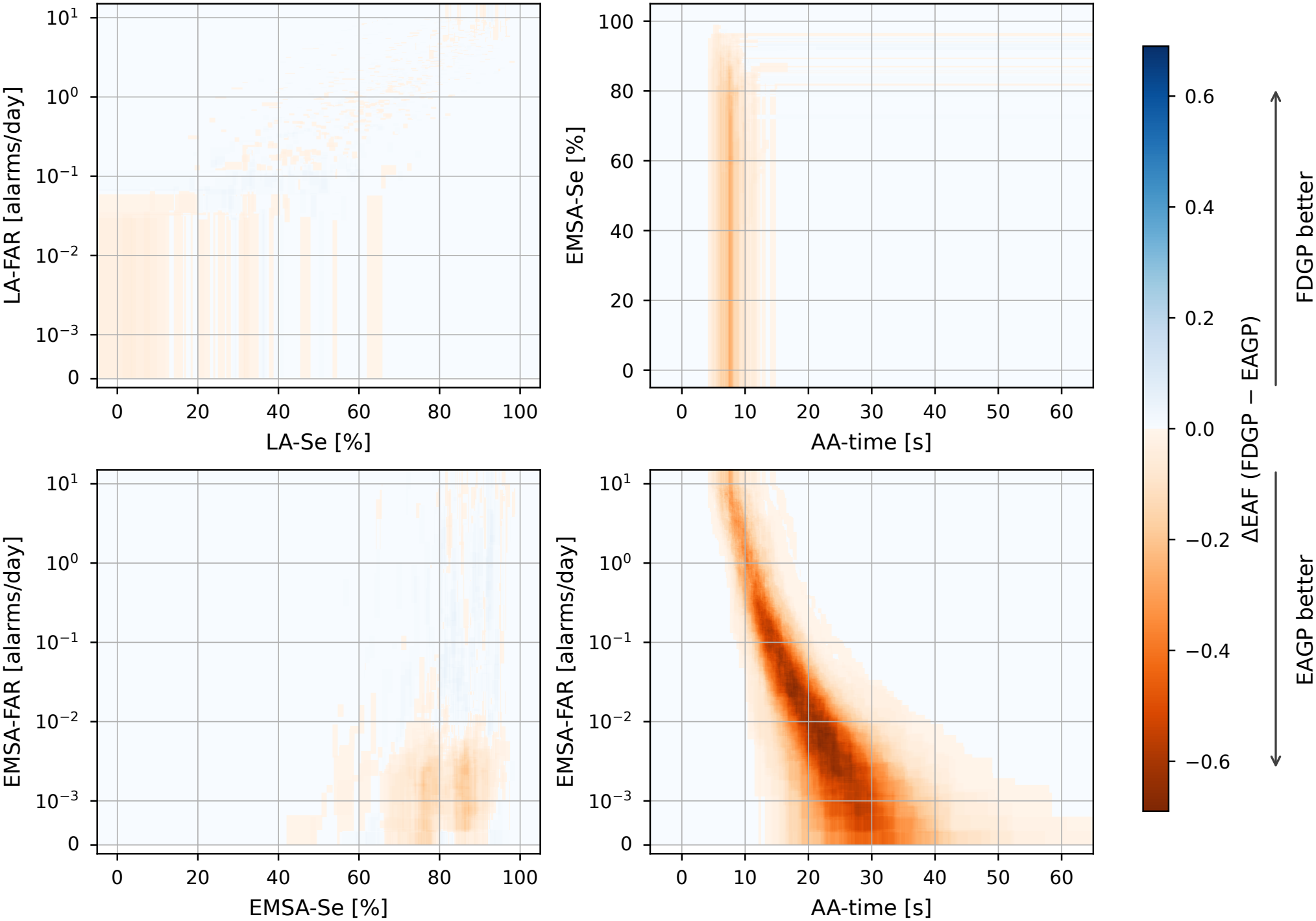
Differences between the empirical attainment functions (EAFs) of the FDGP and EAGP test Pareto fronts over 100 cross-validation splits (ΔEAF = EAF_FDGP_ − EAF_EAGP_) for four two-objective projections. Orange regions were attained in more splits by EAGP, and blue regions in more splits by FDGP. False alarm rates are shown on a logarithmic scale.

### 4.5. Sensitivity and robustness analyses

The main analysis rests on one analysis choice and two modeling assumptions (Section 3.10). For the analysis choice, normalizing the objective space to the observed range of the test operating points instead of the clinical box did not change any conclusion of the indicator analysis (Table 12). For the modeling assumptions, the test Pareto sets were re-simulated with a random-walk extension of the sensor evidence and with faster and slower wearer responses (Table 11). In all variants, EAGP achieved a higher hypervolume than FDGP, was better on all four secondary indicators, and had a significantly lower EMSA-FAR from an AA-time of 8.5 s onward. The width of this AA-time range and the size of the reduction depended mostly on the response curve: slower wearer responses widened the range and increased the reduction, and faster responses narrowed it.

**Table 11.** Robustness analyses, with one modeling assumption changed per variant: hypervolume difference with 95% confidence interval (CI), the largest Holm-adjusted *p*-value of the secondary indicators, and the AA-time range with a significantly lower EMSA-FAR for EAGP, with the geometric mean EMSA-FAR ratio EAGP/FDGP in parentheses.

|  | **Hypervolume** |  | **Secondary** | **AA-time with lower EMSA-FAR** |  |
| **Variant** | **Difference (95% CI)** | **p** | **Holm p** | **EMSA-Se ≥ 60%** | **EMSA-Se ≥ 80%** |
|---|---|---|---|---|---|
| Main analysis | 0.010 (0.006–0.014) | <0.0001 | ≤ 0.0020 | 8.5–47 s<sup>*a*</sup> (0.19–0.57) | 8.5–46 s (0.16–0.45) |
| Random-walk extension | 0.008 (0.002–0.015) | 0.0040 | ≤ 0.014 | 8.5–47 s<sup>*a*</sup> (0.19–0.56) | 8.5–47 s (0.16–0.45) |
| Faster response | 0.007 (0.004–0.011) | <0.0001 | ≤ 0.0050 | 8.5–29.5 s (0.33–0.52) | 8.5–21.5 s (0.44–0.54) |
| Slower response | 0.013 (0.009–0.017) | <0.0001 | ≤ 0.0004 | 8.5–65 s (0.08–0.43) | 8.5–64.5 s (0.06–0.45) |

<sup>*a*</sup> And intermittently up to 51.5 s.

**Table 12.** Sensitivity analysis: summary indicators as in Table 10, with the objective space normalized to the observed range.

| **Indicator** | **FDGP, median (IQR)** | **EAGP, median (IQR)** | **Difference (95% CI)** | **p** |
|---|---|---|---|---|
| Hypervolume | 0.200 (0.158–0.253) | 0.215 (0.166–0.265) | 0.0119 (0.0072–0.0165) | <0.0001 |
| C-metric<sup>*a*</sup> | 0.016 (0.009–0.029) | 0.483 (0.361–0.570) | 0.4434 (0.3308–0.5560) | <0.0001 |
| R2 | 0.110 (0.099–0.117) | 0.107 (0.097–0.115) | 0.0028 (0.0010–0.0047) | 0.0015 |
| IGD+ | 0.027 (0.024–0.033) | 0.003 (0.002–0.003) | 0.0258 (0.0206–0.0310) | <0.0001 |
| *ε*-indicator<sup>*b*</sup> | 0.145 (0.128–0.161) | 0.044 (0.037–0.060) | 0.1043 (0.0588–0.1498) | <0.0001 |

<sup>*a*,*b*</sup> As in Table 10.

### 4.6. Mechanism analysis

Of the 100 splits, 92 had a validation solution with EMSA-Se ≥ 80% and AA-time ≤ 30 s for both policies (Section 3.11). At these operating points, the median EMSA-FAR was 0.014 alarms/day for FDGP and 0.001 alarms/day for EAGP, at a median AA-time of about 29 s for both.

With a silent wearer, FDGP escalated every local alarm to the EMS after 21.0 s (IQR 20.0–22.0). EAGP escalated arrest alarms after 23.5 s (21.4–25.0), but most false alarms not within 60 s (59.0 s, 57.9–59.6). EAGP thus waited 34.3 s (95% CI 30.6–38.0) longer in false than in arrest alarms (one-sided *p <* 0.0001, 91 degrees of freedom). Automatic cancellation of false local alarms occurred in only 24 of 92 splits; in 53, the optimizer had effectively disabled it by placing *τ*_LA↓_ below the lowest posterior odds reachable during an alarm.

## 5. Discussion

### 5.1. Principal findings

In this study, the EAGP policy improved the trade-off between arrest-to-alert time and false EMS alarms compared with the baseline FDGP policy. At an EMS alarm sensitivity of at least 60%, EAGP produced 43–81% fewer false EMS alarms at arrest-to-alert times of 8.5–47 s, and at equal EMS alarm sensitivity, it alerted the EMS up to 4.4 s earlier. Local alarm sensitivity did not differ at any given false alarm rate, and EMS alarm sensitivity was never significantly lower. The benefit of EAGP thus lay in how quickly and selectively the EMS was alerted.

From a structural point of view, the summary indicators showed that EAGP’s Pareto fronts were better than FDGP’s fronts overall. Hypervolume was modestly higher for EAGP, as improvements in a few objectives only add a relatively thin slice to the total five-dimensional volume. The C-metric indicated that EAGP’s fronts dominated about half of FDGP’s operating points, but hardly the reverse. The IGD+ indicator showed that EAGP’s fronts lay closer to the joint front of both policies than FDGP’s fronts. The R2 and *ε*-indicators were also significantly better for EAGP, suggesting that the improvement held across a wide range of trade-offs between the objectives.

### 5.2. Clinical implications

For clinical use, the reduction in false EMS alarms is the main gain. False alarms cause unnecessary EMS dispatches and may undermine trust in the technology, and EAGP reduced them without delaying EMS alerts or lowering EMS alarm sensitivity. The absolute false alarm rates in this study, however, do not transfer to practice, as the detection model was deliberately weakened (Section 3.3.1); the relative reduction is the more meaningful result. As EAGP only replaces the alarm policy, this reduction adds to that of better detection models.

### 5.3. Mechanism

When attributing the performance gains to the differences in mechanisms, our analysis suggests that the joint accumulation of sensor and wearer non-response evidence, leading to adaptive grace period durations, forms a major contribution. In simulations of non-response scenarios at the same clinical requirements, EAGP waited 34.3 s longer to alert the EMS in false alarms than in arrest alarms, and did not alert the EMS within 60 s in most false alarms, while FDGP waited equally long in both cases by design. EAGP thus escalated arrest alarms about as quickly as FDGP’s fixed grace period, while providing much more time for wearer cancellation during false alarms, consistent with its lower false EMS alarm rates at equal arrest-to-alert time. As the analysis only considers local-to-EMS-alarm times up to 60 s, this contrast is likely a conservative estimate.

Automatic cancellation, the other theorized mechanism, played a smaller role: EAGP canceled false local alarms automatically in only 24 of 92 splits. However, as the BECA-S1 and BECA-S7 studies were acquired independently, and no local alarms were produced in the BECA-S1 study, the wearer’s response to the local alarm (e.g., movement) is not represented in the sensor data. As such evidence against OHCA could trigger automatic cancellation, its use is likely underestimated.

### 5.4. Relation to existing systems

Some of the current systems already apply rule-based checks that resemble automatic cancellation. Google implemented and prospectively tested a staged grace period of 15 s, during which motion cancels the alert, followed by a 20-s stage, in which the wearer must manually cancel [11]. DETECT terminates an alarm upon the return of pulsations [16] and plans to use accelerometry to rule out arrest during continued movement [7, 12]. EAGP generalizes such rule-based checks into a single probabilistic policy layer that can be implemented on top of existing detection models, provided that they yield calibrated likelihood ratios as model output. The policy adds only a scalar Bayesian update per time step on the device, but its likelihood ratios must remain calibrated after deployment, for example on new devices or in new populations, which may require periodic recalibration.

The adaptive grace period duration distinguishes EAGP from earlier wearable OHCA detection systems, which rely on fixed-duration grace periods (Section 2.1). HEART-SAFE plans a 20-second cancellation window in its proof-of-principle app [10], and DETECT has proposed cancelable local alarms [7]. EAGP, instead, adapts its duration to the fused evidence, whereas the closest adaptive delays in other alarm systems follow deterministic rules or heuristic severity levels (Sections 2.2 and 2.3). Building on our earlier analysis of grace period duration [15], this is, to our knowledge, the first study to jointly optimize the detection and alerting chain and to quantify the trade-offs between sensitivity, false alarm rates, and arrest-to-alert time across both alarm stages.

### 5.5. Generalization to other alarm systems

Although developed for OHCA detection, the evidence-aware grace period is not specific to it. Many time-critical alarm systems keep a human in the loop through a cancelable alarm, such as clinical and industrial alarms with fixed delays [13, 19] and fall detectors with cancelable alerts [14]. EAGP can replace such a fixed delay whenever two conditions are met: the detector provides calibrated likelihood ratios, and the time until a human responds to a false alarm can be modeled, for example from a study of response times [15]. Under these conditions, non-response becomes a source of evidence that is fused with the sensor evidence instead of a fixed timer applied after detection.

### 5.6. Limitations

This study also has several limitations. First, as the BECA-S1 and BECA-S7 data were acquired separately, the sensor data do not contain the wearer’s physical and physiological reactions to an alarm, such as arm movement or a rise in heart rate, which likely leads to an underestimation of EAGP’s benefit. Second, the simulated responses were drawn from the same distribution that EAGP uses as non-response evidence. Faster or slower responses changed the size of the benefit, but not its direction (Section 4.5). However, these variants changed the simulated responses and the non-response evidence together; real-life responses that deviate from the modeled distribution would miscalibrate this evidence, and EAGP’s robustness to such a mismatch remains untested. Personalized response evidence, estimated from each wearer’s responses to false alarms, could improve this calibration.

Both datasets are also relatively small and only contain simulated events. The BECA-S1 dataset comprised 60 participants with short occlusions, requiring synthetic extension of the sensor evidence; most EMS alarms for simulated arrests were raised during this extension, but a different extension model did not change the conclusions (Section 4.5). In both studies, events were mainly simulated in daytime conditions, and the participants, mostly male, may not represent women and older wearers well. Performance was evaluated by internal cross-validation only; external and prospective validation with real alarms is therefore needed.

Lastly, the detection model deliberately used a reduced feature set, yielding false alarm rates higher than what can be expected of a deployed system. The absolute false alarm rates observed here may therefore not apply when the system is used in clinical practice, and the benefit of EAGP with a stronger detector remains to be established.

## 6. Conclusion

Coupling the grace period to the evidence for OHCA allowed EAGP to alert the EMS quickly when evidence for an arrest persisted and to wait longer when it was contradicted, reducing false EMS alarms by up to 81% at equal arrest-to-alert time. As false EMS alarms are likely to remain a major barrier to the acceptance of smartwatch-based OHCA detection systems by their end users, the evidence-aware grace period policy offers an improvement that is independent of advances in the detection model itself.

## Data Availability

Individual BECA-S1 sensor and annotation data cannot be shared publicly; the conditions for access are described in the original study. De-identified BECA-S7 alarm response data are openly available at 4TU.ResearchData (https://doi.org/10.4121/e1a2752f-7b98-45e2-bb61-7b1d3eec0b0c) from publication.

## Data availability

Individual BECA-S1 sensor and annotation data cannot be shared publicly; the conditions for access are described in the original study [6].

De-identified BECA-S7 alarm response data are openly available at 4TU.ResearchData (https://doi.org/10.4121/e1a2752f-7b98-45e2-bb61-7b1d3eec0b0c) from publication. The analysis code is available on GitHub at https://github.com/gerbenhup/evidence-aware-grace-periods under the MIT license. The trained models are not shared. The study protocol for both studies is published [4].

## CRediT authorship contribution statement

**Roelof G. Hup:** Conceptualization, Data curation, Formal analysis, Investigation, Methodology, Resources, Software, Visualization, Writing – original draft. **Chaimae**

**Bouchnaf:** Data curation, Investigation, Writing – review and editing. **Hanno L. Tan:** Funding acquisition, Project administration, Supervision, Writing – review and editing. **Reinder Haakma:** Resources, Supervision, Writing – review and editing. **Xi Long:** Conceptualization, Methodology, Supervision, Writing – review and editing. **Rik Vullings:** Conceptualization, Funding acquisition, Methodology, Project administration, Supervision, Writing – review and editing.

## Declaration of generative AI and AI-assisted technologies in the manuscript preparation process

During the preparation of this work, the authors used generative AI (Claude Opus 5.5, Anthropic) for coding assistance and assistance in writing the manuscript. Generative AI was not used to analyze or interpret the data or to draw scientific conclusions. After using this tool, the authors reviewed and edited the content as needed and take full responsibility for the content of the published article.

